# Understanding drivers of zero-dose through learn-by-doing: a thematic synthesis of findings across subnational locations in DRC, Ethiopia, India, Kenya, Nigeria, and Pakistan

**DOI:** 10.64898/2026.12.04.26369705

**Authors:** Nancy Fullman, Patrick Y Liu, Bikila Tesfaye Abdisa, Adebisi Adeyoyin, Taimur Adil, Roha Afaq, Disha Agarwal, Ayushi Agrawal, Hafiz Abdullahi Ahmed, Maimuna Ahmed, Habtamu Belete Akalu, Meerub Amir, John Anthony, Rahel Belete Balkew, Roy Burstein, Mohit Chaurasiya, Krishna Kumar Choudhary, Suresh Kumar Dalpath, Hussaina B Daradara, Tesfaye Amare Demeke, Dejene Duguma, Franklyn Ezumah, Olufunke Fasawe, Amrin Fatma, Prince Friday, Justin C Graves, Uzair Hamid, Jillian Hirano, Andamlak Asfaw Jabbo, Alan Noble John, Anisha John, Yusuf Muhammad Kabir, Anna Kalbarczyk, Mandar Kannure, Hania Qavi Khan, Médard Abedi Mwana Kimbulu, Osée Lieke Likunda, Divya Monga, Ismail Abubakar Nainna, Olivier Lokangaka Nyima, Christopher Obong’o, Tosin Ogunsipe, Shamim Omar, Anna T Rapp, Manish Ratna, Arindam Ray, Minkop Terna Richard, Abdulmumin Saad, Abduljabbar Sa’id, Muhammad Salman, Jenny Sequeira, Vama Shah, Vidhi Sharma, Anusha Shekar, Salisu Sulaiman, Gunjan Taneja, Cyprien Tendo-Bugondo, Nigussie Terefe, Yesunesh Teshome, Deep Thacker, Finina Abebe Ware, Tahir Mohammed Woly, Tove K Ryman

## Abstract

**Background:** Characterizing barriers to vaccination are vital inputs for designing effective interventions. Conventional immunization situational analyses largely draw from national-level measures, programmatic expertise, or quantitative data alone, which may not adequately reflect key needs experienced in areas with high zero-dose (ZD)—unvaccinated—children.

**Methods:** As part of the broader Zero-Dose Learning Agenda (ZDLA), this synthesis sought to: 1) describe key themes about ZD drivers and their root causes across 26 subnational sites in 6 countries (Democratic Republic of the Congo, Ethiopia, India, Kenya, Nigeria, and Pakistan); and 2) summarize implementation lessons by applying learn-by-doing (LxD) approaches for drivers assessments. Grounded in principles of human-centered design and continuous learning, LxD drivers work was conducted by 8 ZDLA country teams via two connected stages: initial assessments to inform intervention co-design, followed by ongoing examinations during intervention implementation. Key activities included triangulating multiple perspectives (i.e., ZD caregivers, frontline health workers, community members, health program managers) from qualitative data collection and existing sources; conducting participatory root cause analyses; and examining gendered factors. Drawing from team-led documentation and reports, cross-country insights were synthesized using thematic analysis to 1) identify patterns in common drivers of ZD and their root causes across ZDLA sites; and 2) characterize strengths and limitations of implementing LxD-informed drivers practices.

**Results:** Across ZDLA sites, many ZD caregivers wanted to vaccinate their children but faced substantial barriers spanning from intent- or access-related factors to challenges with service delivery. Through implementing LxD drivers approaches, ZDLA teams often clarified or reframed prior views of why ZD persisted in their contexts: “fear of AEFI” often masked caregiver concerns about common post-vaccination side effects and underlying system gaps in providing effective counseling or management options; “vaccine hesitancy” reflected negative past experiences with the health system more than views about vaccines themselves; gendered factors intersected with multiple barriers to vaccination, among others. Teams identified qualitative data collection, participatory root cause analyses, and regularly revisiting drivers of ZD as LxD practices that improved how they characterized root causes of ZD and designed interventions to address them. Triangulating multiple data types and perspectives, while crucial to root cause understanding, posed high demands on people-time in most settings.

**Conclusions:** Directly engaging with ZD caregivers and frontline health workers—and regularly revisiting their needs—supported identifying locally-relevant, actionable root causes of ZD. Prioritizing strategies to further streamline and embed LxD-informed drivers practices into current planning and delivery processes could support more responsive immunization programming.

**Teaser Key Message:** Better understanding why children are unvaccinated—and identifying ways to lower vaccination barriers—likely involves moving away conventional drivers assessments, and promoting practices that center data collection and analysis around the lived experiences of caregivers and frontline health workers.

**Key Findings:**

- Non-vaccination rarely results from a single barrier, or higher-level challenges like ‘low demand’ and not ‘reaching’ zero-dose (ZD) households. Instead, ZD often was the outcome of multiple, compounding barriers across intent, access, readiness, and service delivery.
- Implementing learn-by-doing (LxD) practices, as grounded in human-centered design and continuous learning, helped clarify why some drivers of ZD endured in several contexts—and in some cases, reframed how ZD caregiver or frontline health worker needs were understood.
- Several LxD-informed practices strengthened root-cause insights, including triangulating multiple perspectives (including ZD caregivers and frontline health workers) and regularly re-examining drivers of ZD during intervention implementation.

**Key Implications:**

- Embedding learn-by-doing (LxD) practices into existing processes like microplanning or situational analyses could promote greater alignment between immunization programming and local needs related to vaccination uptake.
- Effectively incorporating LxD-informed drivers approaches into existing health system platforms and workflows likely would require streamlining priority LxD activities and investing in capacity-building for key LxD skill sets (e.g., human-centered design, adaptative management, mixed-methods analyses).
- Better understanding why children are zero-dose (ZD)—and regularly revisiting those insights to tailor evidence-based service delivery—could accelerate progress toward reducing ZD worldwide.

## Introduction

Improved childhood vaccination access and uptake, as achieved over the last several decades,^1,2^ reflect a constellation of country-led and global initiatives (e.g., Expanded Programme on Immunization [EPI])^3^, financial investments, and political commitments toward ending vaccine-preventable diseases. Yet gains have stalled,^2^ with vaccination coverage plateauing or declining in many countries between 2010-2019^4,5^—well before disruptions associated with the COVID-19 pandemic. Total zero-dose (ZD) children—proxied as infants who have not received the first dose of the pentavalent vaccine (Penta1) during their first year of life^6–8^—rose sharply in 2020-2021, and still exceeds pre-pandemic levels despite several international ZD-focused efforts.^9,10^ In 2025, an estimated 13.5 million children were ZD globally,^2^ with just five countries accounting for more than 35% of the world’s total ZD burden: Nigeria (2.2. million), Democratic Republic of the Congo (DRC; 788,000), India (679,000), Ethiopia (650,000), and Pakistan (465,000). Altogether, these trends represent an urgent need to better understand what causes ZD—and why current immunization programming is falling short.

Prior work has examined drivers of ZD using a variety of methods. Many quantitative analyses leverage existing household surveys to quantify associations between non-vaccination and caregiver characteristics,^5–12^ including lower parental education or household wealth;^11,12^ lower maternal empowerment in healthcare decisions;^8,12^ and home (versus in-facility) delivery or incomplete antenatal care.^5,9–12^ While such analyses can show notable associations with ZD,^15^ they rarely represent underlying causes of non-vaccination. Furthermore, they risk framing correlates as deterministic rather than markers for broader vulnerabilities. WHO Behavioural and Social Drivers of Vaccination (BeSD) measures —including perceptions about vaccines, norms about vaccination, and prior experiences with routine immunization (RI) services—are increasingly used in drivers assessments.^18–23^ BeSD metrics offer important signals about lower or higher levels of overall vaccine confidence, as well as select caregiver experiences with vaccination services. Nonetheless, many BeSD indicators remain fairly high-level (e.g., concerns about “vaccine safety”), and cannot on their own reflect how caregiver views or experiences have led to non-vaccination. Some multi-country studies use mixed-methods approaches,^16–18^ combining qualitative and quantitative data to characterize factors affecting vaccination. Work conducted in DRC, Mozambique, and Nigeria demonstrates important intersections between caregiver-experienced barriers related to gender, poverty, geographic access, and service experience and their children’s vaccination status. Reviews also have synthesized drivers of ZD across contexts or from different lenses (e.g., gender),^19–23^ emphasizing the multiple deprivations that ZD families experience alongside more proximate drivers like service access.

How drivers assessments are conducted is as important as what they measure. Immunization situational analyses and microplanning—core processes for RI programs—typically include root cause analyses (RCAs) to characterize underlying problems for identified vaccination challenges and guide onward actions for addressing them.^32,33^ In practice, they can experience shortcomings. While existing guidance promotes community engagement,^33,34^ RCAs often are conducted by technical staff without direct inputs from caregivers and frontline health workers (FLHWs); as such, their perspectives and experiences are usually unrepresented. Drivers assessments usually occur every 6-12 months, which can quickly become outdated—especially if original analyses were completed by people further away from local realities. Performing more structured RCAs, and doing so with practices grounded in human-centered design (HCD),^16^ can address at least some of these limitations—particularly by directly involving ZD families, FLHWs, and other key actors in immunization. Continuous quality improvement (CQI) or adaptive management approaches, which seek to regularly identify problems and respond to bottlenecks through defined review processes, also show promise in RI settings,^50,51^ but infrequently have been used for ZD specifically. Altogether, these factors informed the Zero-Dose Learning Agenda (ZDLA), a two-year initiative that sought to better understand why current approaches were failing to reduce ZD, and what could be done differently going forward.^37^ Guided by the hypothesis that top-down, nationally-focused efforts are less well-suited for identifying and responding to more localized needs, ZDLA promoted learn-by-doing (LxD)—as grounded in HCD and CQI/adaptive management principles^38,39^—to 1) diagnose root causes of non-vaccination at subnational levels; 2) co-design interventions that addressed prioritized barriers; and 3) iteratively implement and adapt interventions to address evolving challenges—all while integrating gender responsiveness.^37^

This paper provides a multi-country synthesis about drivers of ZD and the LxD methodologies used to characterize them, as originally assessed and reported by eight ZDLA implementing teams in DRC, Ethiopia, India, Kenya, Nigeria, and Pakistan.^40–48^ Our objectives are two-fold: 1) describe key themes about ZD drivers and their root causes across ZDLA sites; and 2) summarize lessons learned about implementing LxD-informed approaches to identify and respond to barriers to vaccination. In combination, this work offers greater clarity into why some recognized drivers of ZD persist, and early signals around how LxD practices could support more responsive RI programming.

### Synthesis approach

#### Setting

This multi-country synthesis draws from mixed-methods analyses, monitoring insights, and ZDLA implementation reports as conducted in 26 subnational sites in DRC, Ethiopia, India, Kenya, Nigeria, and Pakistan (Table 1). The inclusion of these 6 countries reflects a combination of purposive considerations (e.g., absolute and relative ZD burdens; diversity of health system structures and EPI maturity levels) by the ZDLA funding organization. ZDLA implementation work was conducted by an individual country-based partner (“ZDLA team”) in collaboration with local RI program managers and/or health agencies, as well as FLHWs, facility staff, and district or district-equivalent health team members. Site selection was led by ZDLA teams in partnership with local health programs, typically seeking to represent some mixture of sociodemographic, vulnerability, and/or delivery contexts of ZD priority to country RI programs; more detail is in the supplementary appendix (pp 2-13) and elsewhere.^40–48^

**Table 1.** Summary of ZDLA subnational locations, contexts, and timing of drivers assessments conducted. Further detail about each ZDLA team’s drivers assessment approaches is available in the supplementary appendix (pp 2-13) and elsewhere.^40–48^

| **Country** | **ZDLA team\*** | **Subnational locations and ZDLA sites selected within them** |  | **ZDLA site attributes** |  | **Timing of drivers assessments** |  |
|  |  |  |  | **Estimated ZD prevalence\*\*** | **Additional contextual factors** | **Initial**<br>(prior to intervention implementation) | **Ongoing**<br>(during intervention implementation) |
|---|---|---|---|---|---|---|---|
| DRC | [DRC ZDLA team] | Tshopo province | 3 rural health zones | 44-62% | Riverine/forest rural areas | January 2024-December 2024 | December 2024-November 2025 |
|  |  |  | 1 urban health zone | 45% | Urban commercial center |  |  |
| Ethiopia | [Ethiopia ZDLA team] | Afar and Oromia regions | 2 rural woredas, 1 in each region | 21-25% | Pastoralist (Afar); agrarian (Oromia) | August 2024-March 2025 | July 2025-December 2025 |
|  |  | Addis Ababa region | 1 urban woreda | 3% | Urban slum undergoing rapid population growth (i.e., in-migration from other regions) | June 2024-August 2024 | January 2025-December 2025 |
| India | [India ZDLA team 1] | Uttar Pradesh (UP) state | 4 rural blocks | 2-6% | High dispersed ZD households | January 2024-July 2024 | February 2025-November 2025 |
|  | [India ZDLA team 2] | Bihar, UP states | 4 rural districts, with select blocks and SCs per district | 1-3% | Cross-border migration with Nepal for some districts; limited infrastructure and flood-prone areas | January 2024-July 2024 | April 2025-November 2025 |
|  | [India ZDLA team 3] | Bihar, UP states | 3 urban districts, with 2 UPHCs per district | 2-17% | Urban slums with high population mobility and informal settlements | April 2024-July 2024 | February 2025-November 2025 |
| Kenya | [Kenya ZDLA team] | Homa Bay and Turkana counties | 2 rural sub-counties, 1 in each county | 2-6% | Fishing town (Homa Bay); Pastoralist (Turkana) | January 2024-July 2024 | April 2025-November 2025 |
| Nigeria | [Nigeria ZDLA team] | Kano state | 2 rural LGAs | 42-46% | Dispersed settlements and hard-to-reach clusters of households | August 2023-July 2024 | October 2024-December 2025 |
|  |  |  | 1 urban LGA | 31% | Metropolitan |  |  |
| Pakistan | [Pakistan ZDLA team] | Karachi division | 3 urban SHRUCs | 13% | Urban informal settlements with limited infrastructure | September 2023-September 2024 | January 2025-November 2025 |

\*ZDLA teams have been de-identified for peer review, and are thus reported as “[Country ZDLA team]”.
\*\* ZD prevalence estimates originated from difference sources and may not be directly comparable across countries or contexts. For DRC, Nigeria, and Kenya, estimates are for the year 2023 from IHME’s December 2024 update. For Ethiopia, estimates are from the CHAI 2024 household surveys conducted in each woreda. For Pakistan, estimates are for year 2023 from the TPVICS SHRUCS R3 survey. For India, estimates originated from NFHS 2019-2021 (NFHS-5) and/or program monitoring data.
ZD=zero-dose. ZDLA=Zero-Dose Learning Agenda. SC=sub-center; UPHC=urban public health center; LGA=local government area; SHRUC=super-high-risk Union Councils

### ZD drivers assessments and LxD implementation: ZDLA team approaches and documentation

#### Drivers identification approaches

ZDLA teams’ drivers work occurred in two connected stages: 1) initial drivers assessments to inform intervention co-design; and 2) following intervention co-design and initial implementation, revisiting ZD drivers as part of continuous review and adaptation cycles. Exact approaches used for data collation and collection, analysis and triangulation, RCAs, and synthesis varied across ZDLA teams, as detailed in the supplementary appendix (pp 2-13; Supplementary table 1) and accompanying papers; ^38,40–48^ nonetheless, all ZDLA teams applied four shared LxD-informed practices (Table 2).

**Table 2.** LxD-informed practices for drivers assessments, as conducted by ZDLA teams. Further detail about each team’s work is available in the supplementary appendix (pp 2-13) and elsewhere.^40–48^

| **ZDLA goal** | **LxD-informed practice** | **Summary of what ZDLA teams did** |
|---|---|---|
| **Directly understand the experiences, needs, and challenges** of key groups involved in childhood immunization – *particularly but not limited to families with ZD children* | **Conduct qualitative data collection,** including key informant interviews (KIIs), in-depth interviews (IDIs) and/or focus group discussions (FGDs)<br>**Collate existing data sources,** including routine health system or program monitoring data (e.g., DHIS2), secondary analyses of survey data, published studies, and grey literature | ***Initial drivers assessments***<br>• All ZDLA teams conducted qualitative data collection with ZD caregivers, frontline health workers (FLHWs), and EPI managers or local health officials; a subset of ZDLA teams conducted qualitative data collection with extended family members like in-laws, community leaders and actors (e.g., religious leaders, traditional health practitioners)<br>• Half of ZDLA teams (4/8 – those in Ethiopia, Kenya, Nigeria, and one in India) conducted net new quantitative data collection in the form of household surveys, profiling exercises and/or rapid facility assessments |
| **Characterize underlying root causes of non-vaccination,** as experienced by ZD families and health system actors alike | **Triangulate evidence from multiple perspectives and conduct collaborative root cause analyses** with key groups involved in childhood immunization | ***Initial drivers assessments***<br>• All ZDLA teams (8/8) used frameworks like the EGH Vaccine Delivery Framework<sup>50–53</sup> (Box 1) and the UNICEF Journey to Health & Immunization Framework<sup>54</sup> to systematically organize, triangulate, and examine driver insights<br>• All ZDLA teams (8/8) conducted some kind of participatory RCAs to characterize root causes of identified drivers, using tools like ‘5 Whys’,<sup>73</sup> fishbone diagrams, journey mapping, and issue trees, among others.<sup>54</sup><br>• For most ZDLA teams, RCA analyses were conducted as part of HCD workshops with ZD caregivers, FLHWs, and EPI managers that aimed to validate ZD drivers, understand their root causes, prioritize drivers for intervention, and co-design interventions that expressly targeted them.<sup>38</sup> |
| **Reflect—and respond to—changes in key factors contributing to non-vaccination** | **Reexamine drivers and root causes of ZD during intervention implementation,** on the basis of regularly collected feedback from intervention implementers and beneficiaries via qualitative data, exit interviews, and/or monitoring data | ***Ongoing drivers assessments***<br>• All ZDLA teams used collaborative review processes (e.g., monthly after-action reviews [AARs]) to review implementation data, and noted any changes or emergent drivers of ZD through Excel-based change logs and implementation trackers. Such insights often informed onward intervention adaptations,<sup>38</sup> with the goal of better addressing key needs identified by intended beneficiaries (i.e., typically ZD caregivers or FLHWs).<br>• Many ZDLA teams conducted lighter-touch RCAs during these review processes. |
| **Recognize gendered causes of ZD** and potential unintended consequences that could reinforce harmful gender norms or roles | **Expressly assess gender-related barriers to vaccination throughout implementation**, via gender-responsive facilitation and resources | • All ZDLA teams used in-line prompts, gender analysis resources (e.g., Gender Analysis Framework,<sup>74</sup> Immunization Agenda 2030 gender guide<sup>65</sup>), and gender-responsive facilitation to examine gendered factors—including norms, roles, and power dynamics—and how they affected barriers to vaccination throughout implementation.<sup>49</sup> |

#### ZDLA team documentation and reflections

To support broader implementation learning, ZDLA teams documented 1) evidence about drivers and causes of ZD across the subnational locations where they worked; and 2) self-reported process reflections about applying LxD-informed practices for driver assessments. Supplementary table 2 provides examples of LxD learning prompts used during the initiative, as focused on ZD drivers, and below are summaries of how ZDLA teams documented their work.

##### Initial drivers assessments

ZDLA teams synthesized their findings at the subnational level as mapped to the EGH Vaccine Delivery Framework (Box 1), with driver themes organized by EGH domains, sub-domains, and components (Supplementary table 3). Specific outputs varied by team, but usually involved a mixture of presentation-based reports, Excel-based workbooks, and individual data files. Gendered factors were examined for each driver theme, as described by Kalbarczyk and colleagues.^49^

##### Ongoing drivers identification during intervention implementation

ZDLA teams used Excel-based change logs and implementation trackers to regularly reflect on evolving or emergent ZD driver insights as they iteratively implemented interventions designed to address prioritized drivers of ZD.^38^ ZDLA teams shared quarterly updates during 2025, both asynchronously through physical documentation files and synchronously through structured discussions with global ZDLA collaborators. All ZDLA teams completed presentation-based reports in which they described if, and then how, their understanding of drivers and root causes of ZD changed during the initiative.

###### BOX 1.

Exemplars in Global Health (EGH) Vaccine Delivery Framework: bringing together key drivers that can facilitate or hinder childhood vaccination

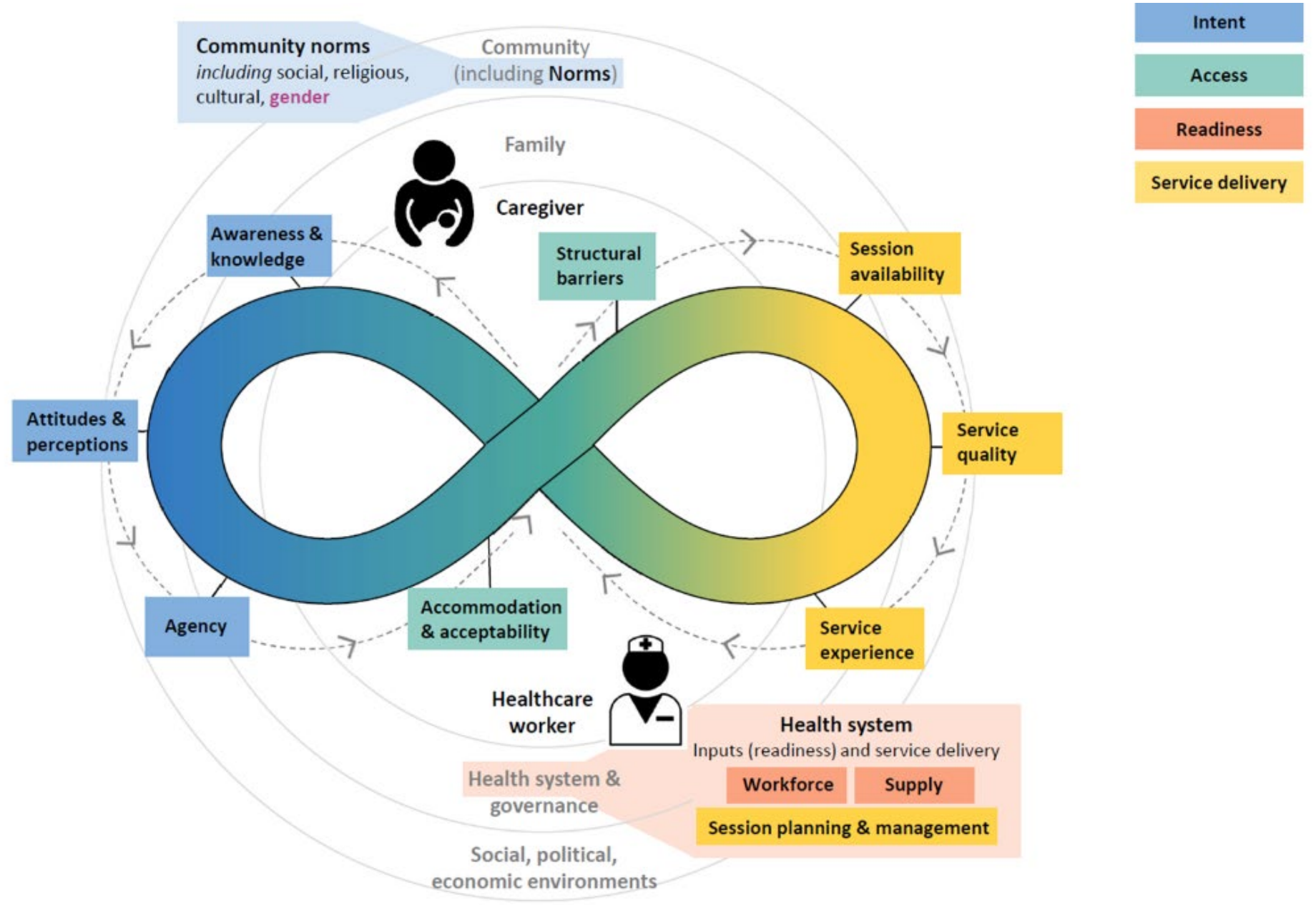

The EGH Vaccine Delivery Framework is a conceptual model describing a spectrum of demand- and supply-side drivers of vaccination. Originally developed for the Exemplars in Vaccine Delivery project (2018-2022)^50–53^ and regularly adapted for bespoke analyses or new applications, four domains represent the most proximal drivers of vaccination:

- **Intent:** How awareness and knowledge, attitudes and perceptions, norms, and agency contribute to caregiver decision-making and ultimately their intentions to vaccinate.
- **Access:** Ability to access and afford the direct and indirect costs to seek vaccination services when and where they are offered.
- **Readiness:** Health system capacity—including workforce, supplies, and infrastructure— to provide vaccination services for communities who seek them
- **Service** Delivery: Health system delivery of quality vaccination services, spanning from mobilization, sessions, and after-care support, and how clients experience them.

For ZDLA purposes, using a journey-based visualization of the framework^37^ —as adapted from the UNICEF Journey to Health & Immunization diagram^54^—had two main benefits: 1) improved representation of how barriers to vaccination may interact with each other; and 2) greater centering of analyses around caregiver and FLHW experiences.

### Cross-country synthesis of ZD drivers and lessons learned about implementing LxD-informed drivers approaches

#### Overview

Drawing from ZDLA team documentation sources (*n*=8 teams), two analysts (NF and PYL) conducted thematic syntheses to 1) characterize ZD drivers and root causes identified across ZDLA sites; and 2) examine success factors and challenges associated with implementing LxD-informed drivers approaches. Extractions and coding generally occurred in parallel first, with one analyst conducting these steps for given ZDLA team. The two analysts then reviewed extractions and corresponding themes across teams, calibrating codes as applicable. Extractions and coding were largely completed in Excel-based files, supplemented by narrative summaries written by each analyst. Review and feedback by ZDLA teams were incorporated on a regular basis during the initiative.

#### Synthesis of ZD drivers

Two analysts synthesized ZD drivers across ZDLA sites, using the EGH Vaccine Delivery Framework (Box 1) as the primary organizing structure. First, the analysts consolidated each team’s drivers data into a common Excel-based coding matrix. Second, they built a codebook from the framework’s domains (Intent, Access, Readiness, and Service delivery) and sub-domains (Supplementary table 3) and applied it deductively to site-level qualitative and quantitative evidence. Driver themes that did not align with existing constructs were coded inductively and added to the codebook. Both analysts independently coded sites, compared codes, and resolved discrepancies through discussion. The final codebook was then applied to all sites, supporting cross-site comparisons for all inductively-derived codes. To reflect whether (and if so, how) understanding of drivers changed through applying LxD approaches, the two analysts extracted and synthesized self-reported reflections from teams’ final reports using the same process.

#### Synthesis of LxD-informed drivers approaches

To characterize ZDLA teams’ experiences with LxD-informed drivers practices, the two analysts drew from qualitative responses to learning prompts (Supplementary table 2) and teams’ final reports. The analysts extracted relevant text into a common Excel matrix and coded themes in two complementary ways: 1) deductively, based on the four LxD-informed drivers practices (Table 2); and 2) inductively, for strengths, challenges, and adaptations. Results are reported relative to the total number of ZDLA teams (*n*=X/8).

### Ethical considerations

ZDLA teams obtained ethical approvals through local ethics boards, or in some cases, used programmatic data with approval from relevant government health entities; details are provided in Supplementary table 4, and elsewhere.^40–48^

## Results

### Synthesized themes about ZD drivers and their root causes across ZDLA sites

#### Common—and less common—ZD driver themes across ZDLA sites

Several drivers of ZD occurred in most ZDLA sites, spanning across EGH domains (Intent, Access, Readiness and Service Delivery) and reflecting important interactions between caregiver-experienced barriers to vaccination, FLHW constraints, and health system challenges that ultimately contributed to non-vaccination (Figure 1). Gender-related drivers of ZD also emerged across all domains, affecting ZD caregivers and FLHWs alike (Supplementary figure 1; further detailed by Kalbarczyk and colleagues^49^). In contrast, some ZD drivers occurred in more limited settings. For instance, physical access barriers and inconsistent outreach session availability were more common in rural sites, while trust deficits in vaccines or vaccination were more pronounced in select locations (i.e., ZDLA sites in Karachi, Pakistan, and Uttar Pradesh [UP] and Bihar, India), often reflecting prior negative experiences with the health system (Supplementary figure 2).

**Figure 1.**
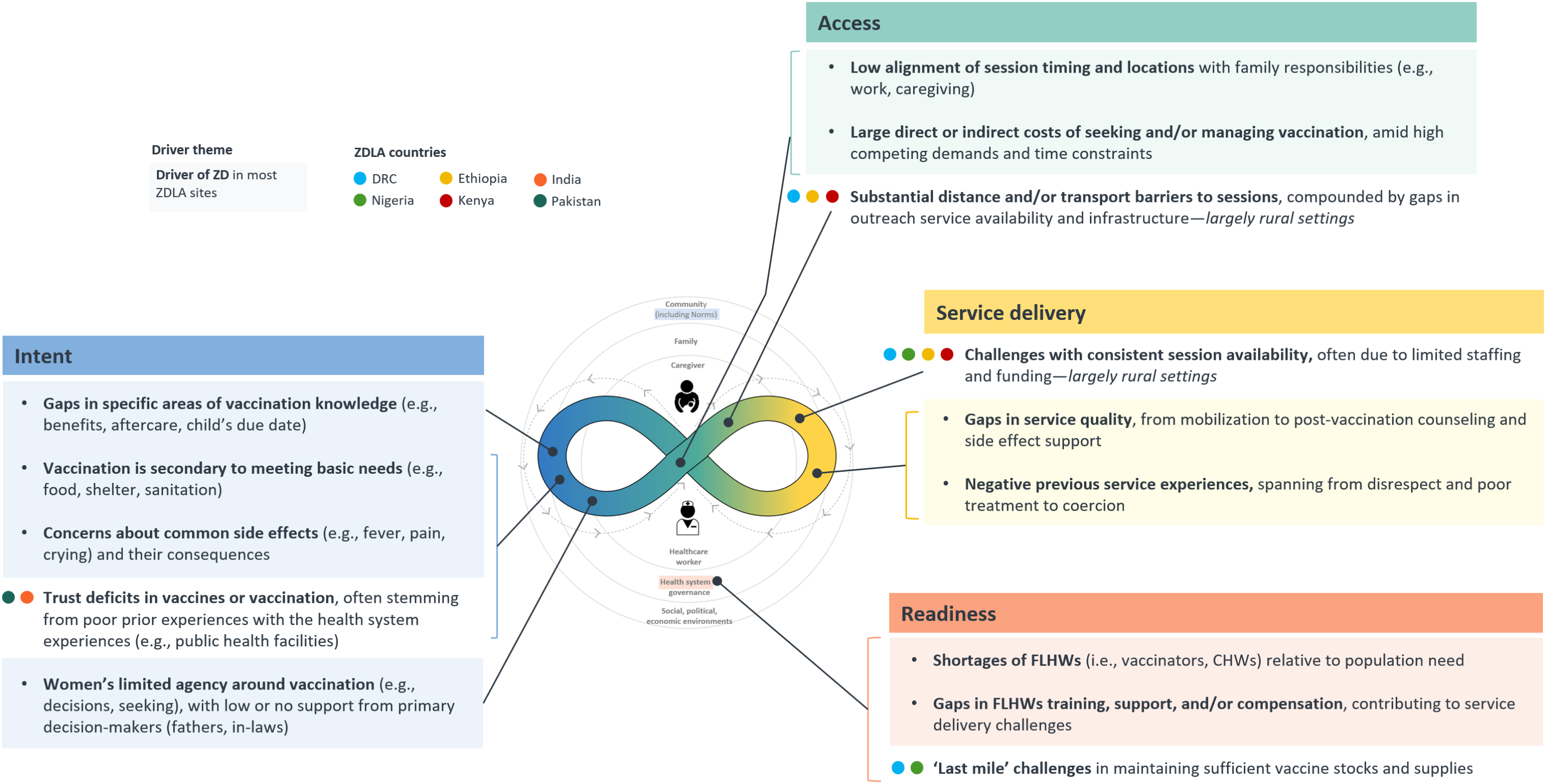
Common drivers of ZD across ZDLA sites by EGH domains. Highlighted driver themes indicate their presence as a ZD driver in most ZDLA sites. ZD drivers that occurred in more limited settings are indicated by color-coded dots for each country, reflecting the presence of this driver in at least one ZDLA site for that country. This figure was adapted from the overall ZDLA synthesis.^37^

Below we highlight six key themes about ZD drivers, as synthesized across subnational sites and ZDLA team-reported experiences—all of which clarified or reframed prior views of why ZD persisted where they worked. Further insights about specific contexts and topics (e.g., gender) are available elsewhere in this supplement.^38,40–49^

#### Driver theme 1: Most ZD caregivers are not against vaccination—instead, many ZD families want to vaccinate their children but face substantial barriers to doing so

Across ZDLA sites, FLHWs and community leaders often viewed ZD caregivers as unwilling to vaccinate their children. Through triangulating perspectives from ZD caregivers themselves, ZDLA teams found that most caregivers were not against vaccination—in fact, 22% to 94% of ZD caregivers across sites reported wanting to vaccinate their children (Figure 2). Furthermore, some ZDLA teams highlighted that ZD caregivers expressing uncertainty, or even not wanting to vaccinate one’s child at present, did not inherently reflect resistance to vaccination. Instead, ZD caregivers often expressed that if their underlying needs were better recognized by the health system, they could be open to vaccination. For example, in Kano, Nigeria, a rapid health facility assessment found that >50% of surveyed FLHWs reported inadequate “knowledge and awareness” as a main reason why ZD was high in their communities (e.g., “*Some parent[s] are ignorant and don’t know the importan[ce] of the vaccine to the children”–Community Health Extension Worker, Kano, Nigeria*). In contrast, surveyed ZD mothers indicated bringing vaccination services to their home (33% to 42% among ZDLA sites) and more support from their husband (12% to 31%) would make vaccination easier for them. Qualitative data from ZD mothers in Kano echoed these sentiments: *“I don’t have enough time, that why I didn’t take her to the hospital and get the injection”* and “*Only if the father permits me I will take him out for vaccine.”*

**Figure 2.**
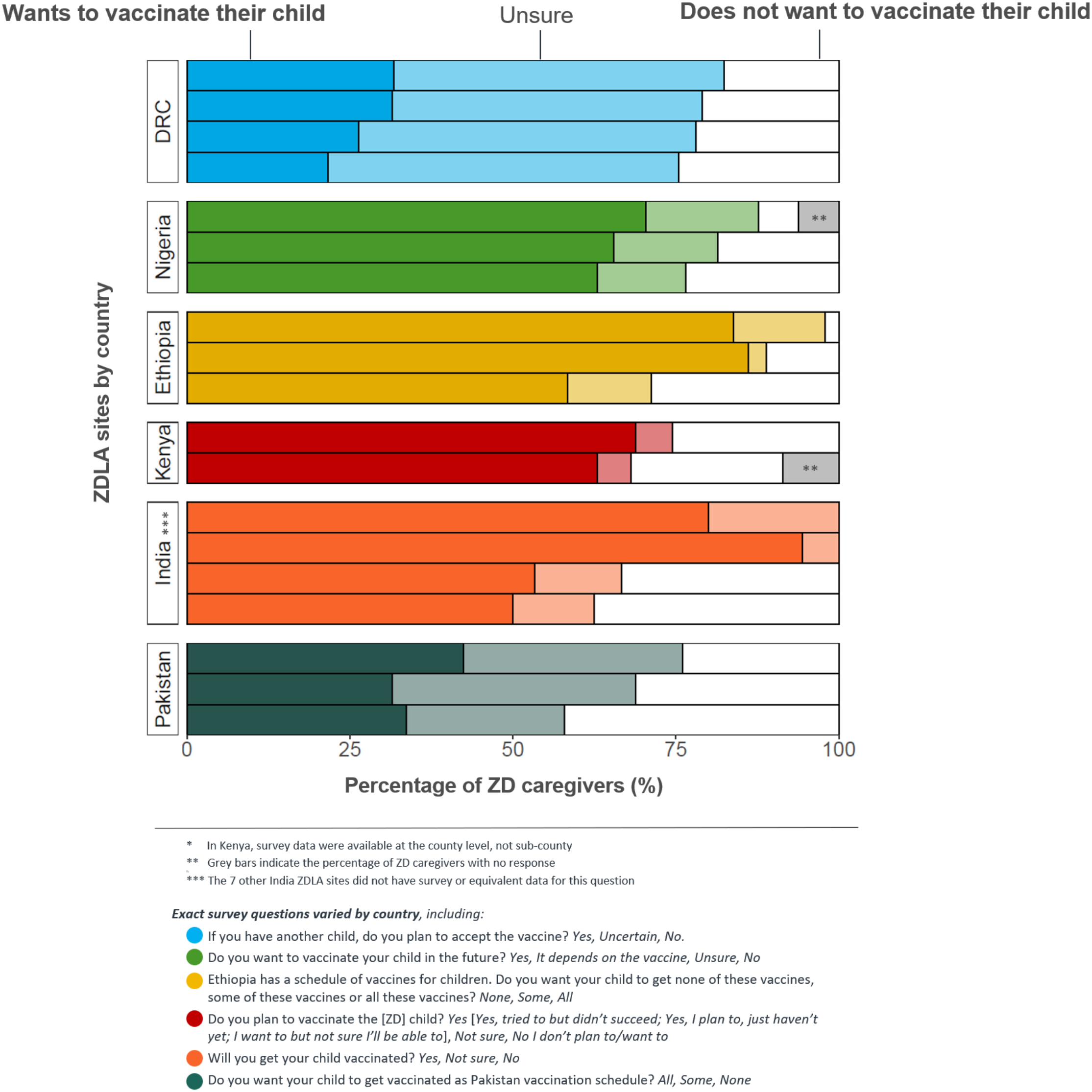
ZD caregiver responses around vaccination intent, across ZDLA sites. Data reported here reflect different survey questions and response options, as well as survey designs; as such estimates should not be viewed as directly comparable across sites, and instead offer relative signals of vaccination intent. Further detail about data sources and corresponding estimates can be found in the supplementary appendix (pp 2-13; Supplementary table 1). This figure was adapted from the overall ZDLA synthesis.^37^

#### Driver theme 2: “Fear of AEFIs” masked ZD caregiver concerns about post-vaccination side effects and their management

Across ZDLA sites, “fear of AEFI” initially was viewed as a primary driver of non-vaccination. FLHWs and community leaders frequently said such fears resulted from ZD caregivers viewing vaccines as unsafe or harmful to their children, and often cast ZD families as caregiver as ignorant or misinformed. In contrast, based on triangulating ZD caregiver perspectives, all ZDLA teams found that this umbrella term typically hid important distinctions about side-effect concerns—as well as the underlying factors behind those concerns (Figure 3). For most ZDLA sites, “fear of AEFI” usually meant concerns about common side effects (e.g., fever, pain, crying) and their potential consequences in caregivers’ daily lives. Managing post-vaccination side effects often involved additional caregiving demands, medication costs, time away from work, household disruptions, and/or spousal conflicts—all of which posed additional burdens that few ZD families could accommodate. For some ZD families, a wider range of concerns led to non-vaccination, including past experiences with infection, severe outcomes attributed to vaccination (e.g., paralysis, death), and views of vaccination as intentionally harmful (e.g., vaccination as a means of population control).

**Figure 3.**
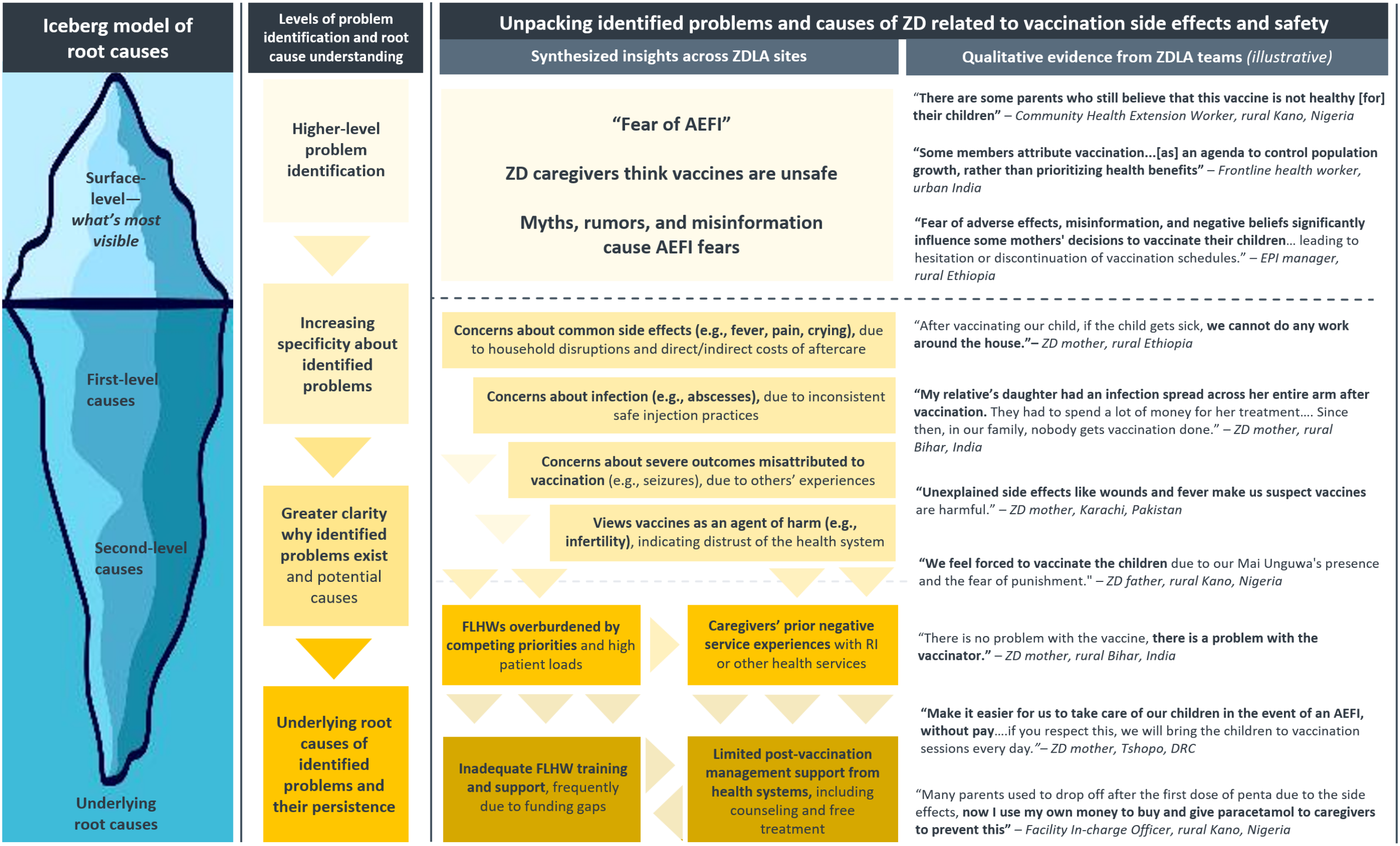
Unpacking identified problems and root causes of ZD related to concerns about post-vaccination side effects, as synthesized across ZDLA implementing teams. This figure was adapted from the overall ZDLA synthesis.^37^

Most ZDLA teams found that side-effect concerns often stemmed from caregivers not receiving counseling about post-vaccination expectations (e.g., low-grade fever reflects an expected immune response) and management options (e.g., cold compresses, paracetamol). Ongoing system challenges experienced by FLHWs, including high workloads amid infrequent training and low financial support, limited the consistent provision of person-centered counselling and aftercare. Without FLHW and broader system support, caregivers commonly were left on their own to understand or manage post-vaccination side effects. Subsequently, either based on personal experiences or those of others, caregiver concerns, fears, and misconceptions could easily be reinforced and result in non-vaccination—especially in settings where trust in the health system was already tenuous.

#### Driver theme 3: Physical proximity to vaccination does not equate to functional access to services for many ZD families

In several ZDLA sites, physical access to vaccination was not considered a problem—in general and particularly where families lived within recommended distances of facilities or outreach sites. However, most ZDLA teams found ZD families and FLHWs experienced substantial access challenges beyond proximity alone: many ZD caregivers face high competing demands and indirect costs to seeking vaccination, often resulting in low functional access to RI services (Supplementary figure 3). In parallel, existing RI service delivery and planning processes contributed to widening gaps between physical and functional access in many sites.

For instance, where fixed or outreach sessions were generally available, many ZD caregivers still could not access them due to poor alignment with their daily routines (e.g., sessions occurring weekday hours that conflicted with work or household responsibilities): *“They say that the vaccine doses will be provided till 4 pm, not after that. Then how can I go? At night there are no sessions, I cannot go then either.”–ZD mother, rural UP, India.* Where sessions were less consistently available, and/or travel to vaccination sites posed large indirect costs (e.g., long travel times due to distance or poor road infrastructure) seeking services quickly could become a secondary priority—especially when many ZD families were struggling to meet basic needs each day. In some contexts, rapid urbanization and high in-country migration left sizeable populations missed by routine data systems; as a result, such populations were essentially invisible to key RI programming activities (e.g., session planning, mobilization). In a similar vein, functional access was further limited in settings when local service delivery functions did not account for known community practices, including seasonal migration for pastoralist communities in rural Ethiopia and Kenya, as well as customs related to pregnancy and delivery (e.g., women temporarily returning to maternal homes in India sites).

#### Driver theme 4: ZD as an outcome of prior negative experiences with the health system

Across ZDLA sites, non-vaccination was largely viewed as a ‘demand’ problem—in general and particularly when health system capacity was high. Conversely, ZDLA teams found that poor experiences with the health system—RI services or otherwise—often fueled negative sentiments toward vaccination and discouraged caregivers from seeking services again (Supplementary figure 4). For some ZD families, poor service quality or service experiences from vaccinating an older child would lead them to stop seeking RI services for all other children. For others, negative experiences with broader health services in the public sector would lead to seeking care from private or informal providers—of whom usually lacked formal roles and connections for RI. Lastly, many ZD families were frustrated by health systems’ singular focus on vaccination, particularly when more immediate needs felt underrecognized (e.g., food, shelter) and expected services were not received (e.g., financial incentives for immunization in Kano, Nigeria). Across ZDLA sites, low health system support of FLHWs—many of whom faced high workloads with minimal technical and financial resources—was an underlying cause for caregiver-experienced challenges. Ongoing workforce shortages and funding gaps, alongside program pressures to meet performance targets, hindered FLHWs in consistently providing quality, person-centered services, as reflected by a FLHW in urban India: *“We can’t do our job properly, Sir….we can’t deliver the vaccination message, and we don’t have time. How can we manage?”*

#### Driver theme 5: Gendered barriers directly affect caregivers’ abilities to vaccinate their children, while limiting gender norms can be reinforced by how health systems operate

For all ZLDA sites, prevailing views about gendered barriers to vaccination primarily focused on women and their individual characteristics (e.g., educational attainment, empowerment measures). Furthermore, addressing inequitable gender roles or norms was frequently considered outside the health system’s remit. In contrast, ZDLA teams reported gendered factors having multiple influences in non-vaccination, ranging from more proximate barriers to vaccination (e.g., women’s high competing priorities each day, limited access to financial resources) and entrenched norms (e.g., unequal caregiving burdens and agency).^49^ In addition, ZDLA teams identified several areas where current health system operations reinforced gender-related barriers to vaccination. Examples included only prioritizing mothers for counseling, even though other family members held primary decision-making power (e.g., ZDLA sites in Nigeria, India, and Pakistan); and maintaining vaccination session locations, timing, and/or modalities that were either incompatible with mothers’ routines or failed to account local gender norms (e.g., women’s limited mobility without accompaniment or approval). Lastly, female FLHWs often faced similar gendered barriers as the communities they served, but received little accommodation. As a result, completing RI tasks and activities like mobilization could be quite challenging, as reflected by a FLHW in rural Bihar, India: *“I am also someone’s bahu [daughter-in-law]. I cannot be spending so much time outside.”*

#### Driver theme 6: Many ‘intractable’ or ‘context-specific’ ZD challenges could be reduced if root causes for their persistence—health system operations and behaviors—were addressed

Across sites, ZDLA teams reported that several drivers of ZD were viewed as ‘lifestyle’ characteristics (e.g., migratory practices, anti-vaccination beliefs associated with religious groups) or being too context-specific for meaningful action by RI programs. After triangulating perspectives across groups, ZDLA teams found that many of these ‘intractable’ challenges had entry points for intervention—if health system actors were open to shifting how they identified and responded to the needs of ZD families, community leaders, and FLHWs (Figure 4). In most settings, three main health system behaviors were considered root causes: 1) low direct engagement with ZD families and FLHWs, which limited visibility into their priorities and vaccination barriers; 2) centrally-designed RI strategies without policy —and funding— flexibility for adapting programming to local realities; and 3) health system actors viewing caregiver challenges as unchangeable (“cultural beliefs”, “illiteracy”) rather than reconsidering service delivery functions and their alignment with community needs. For example, in Afar, Ethiopia,^55^ bringing together ZD caregivers, FLHWs, and EPI managers for participatory RCAs recast seasonal migration among pastoralist communities as a service delivery problem to address (i.e., adjust outreach planning and implementation to align known migration patterns), not a cultural barrier. Another example came from Tshopo, DRC, where iterative engagement with influential religious leaders showed exclusion from EPI processes was the main challenge, not opposition to vaccination.^40^ By inviting their involvement in key RI activities like microplanning, religious leaders became immunization advocates rather than perceived adversaries.

**Figure 4.**
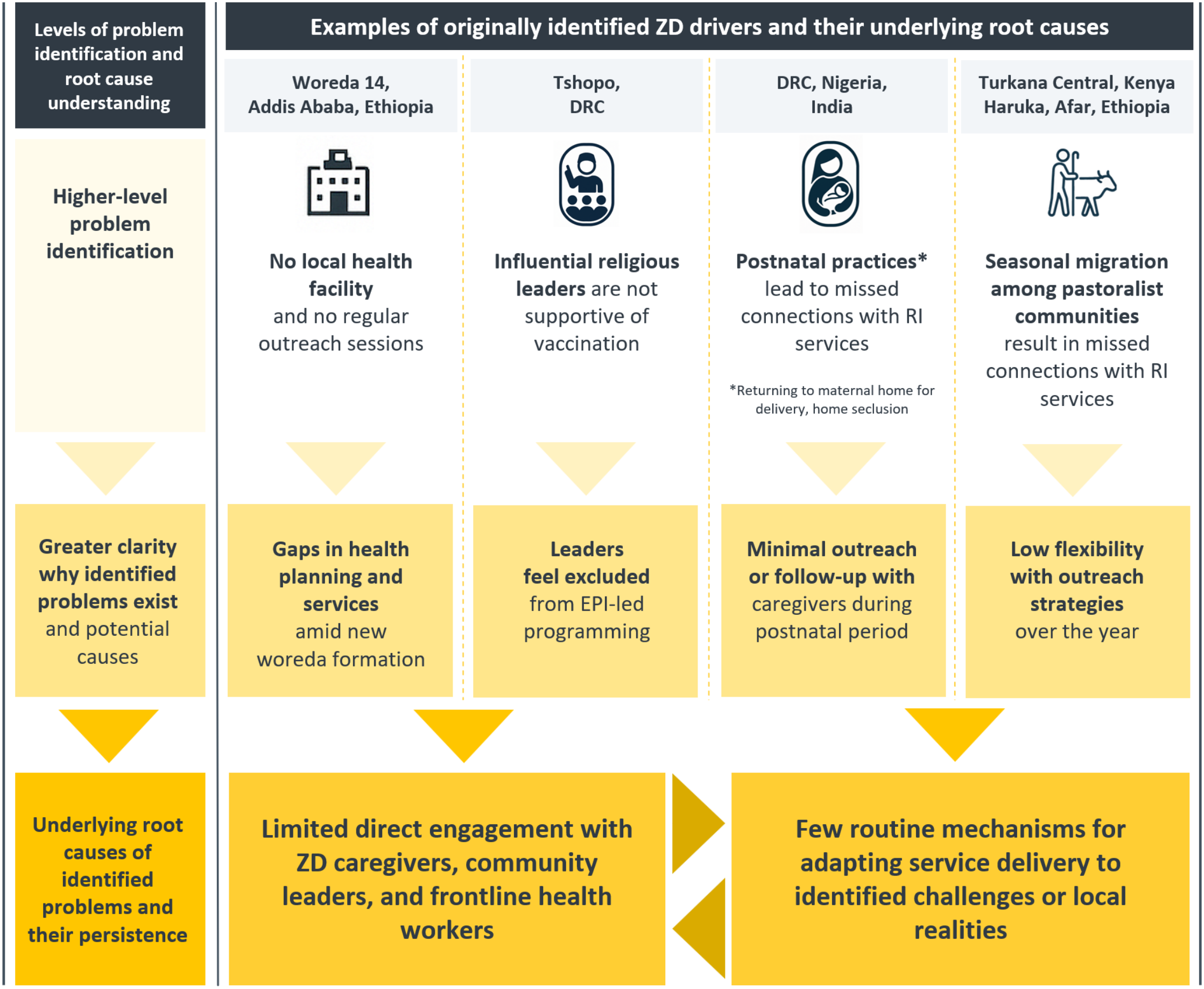
Examples of unpacking originally identified ‘context-specific’ drivers of ZD and underlying root causes originating common health system operations and behaviors. This figure was adapted from the overall ZDLA synthesis.^37^

### Synthesized lessons learned about implementing LxD-informed drivers practices

In the sections that follow, we summarize key findings from ZDLA teams’ self-reported experiences with implementing LxD-informed drivers practices, highlighting both benefits and challenges.

#### Team-reported benefits of implementing LxD-informed drivers practices

##### Person-centered qualitative data collection supported root-cause understanding

All ZDLA teams (8/8) identified qualitative data collection, as conducted through KIIs/FGDs and HCD workshops, as vital to understanding root causes of ZD. Quantitative data, including BeSD measures, system indicators (e.g., fixed and outreach session completion rates, stockouts, HCW supervision data), and coverage estimates, provided important signals into what problems existed in a given location; however, on their own, such data could not explain why key challenges were occurring. Qualitative data, as centered around the lived experiences of ZD caregivers and FLHWs, served as a main evidence source for characterizing root causes and identifying entry points for intervention. For example, several ZDLA teams had quantitative data based on the BeSD question on confidence in health workers (“How much do you trust the health workers who give children vaccines?”^56^), which signaled that low trust could be a potential barrier to vaccination. Through KIIs and FGDs with ZD caregivers and FLHWs, ZDLA teams gained insights into what was eroding trust for ZD caregivers, such as receiving expected services or incentives and experiences of poor service quality or disrespect at public facilities— and what health system conditions were perpetuating them (e.g., overburdened FLHWs with limited support or resources).

##### Triangulation across multiple perspectives clarified underlying root causes of ZD

All ZDLA teams (8/8) reported triangulating perspectives among key immunization actors markedly strengthened how they understood root causes of ZD in their contexts. Across ZDLA sites, ZD caregivers, FLHWs, and community leaders rarely had been asked to participate in RI processes or to directly share their experiences. Directly including them alongside EPI managers and health officials helped to validate, clarify, or in some cases reframe prior characterizations of ZD root causes*: “It is truly remarkable to witness ZD mothers, community leaders, and traditional healers teaching us about vaccines….their firsthand experiences are…transforming the way we approach community-based health interventions.” –Regional EPI manager, Ethiopia*. Most ZDLA teams (7/8) also noted that triangulation supported examining demand- and supply-side factors all together, rather than separately with different stakeholders—which facilitated identifying service delivery gaps as a cause of many caregiver-experienced barriers to vaccination (e.g., concerns about post-vaccination side effects stemming from gaps in vaccinator counseling or management options).

##### Participatory root cause analyses strengthened breadth and depth of shared insights

Conducting participatory RCAs with key immunization actors, inclusive of ZD caregivers and FLHWs, was viewed as critical to understanding ZD drivers and root causes by all ZDLA teams (8/8). Structured HCD tools like journey mapping and ‘5 Whys’ helped unpack interactions between different vaccination barriers, and expert facilitation supported discussions about sensitive topics that can be easily missed or avoided in conventional drivers assessments (e.g., spousal conflict related to post-vaccination side effects; pressures to meet performance targets). ZDLA teams viewed deliberate efforts to create safe, inclusive environments as vital to promoting such openness, such as mitigating power dynamics between FLHWs and health officials. Teams also reflected on how such participation positioned ZD caregivers and FLHWs—intended beneficiaries of RI interventions—as critical sources of knowledge for intervention design. As one ZD mother from Afar, Ethiopia noted: *“We are very happy when we see you writing down our ideas. It has encouraged us to share more, because we can see that our input is being used.”*

##### Reexamining drivers and root causes of ZD often uncovered additional barriers to vaccination

During intervention implementation, all ZDLA teams (8/8) reported identifying drivers of ZD that had not been fully recognized during their initial assessments—a direct result of regularly engaging with ZD caregivers and FLHWs. Teams used these driver insights to refine interventions and better align them to local needs, which in turn fostered greater trust and collaboration with intended beneficiaries. For example, in Tshopo, DRC, managing common side effects—especially their costs—was a major barrier to vaccination.^40^ In response, interventions focused on strengthening and expanding side-effect management services at public facilities were implemented. During UAG sessions with ZD caregivers, the team learned that providing services closer to where caregivers lived and by trusted providers were needed.

Subsequently, the intervention was adapted to integrate vaccination services at nearby private clinics. Another example came from the outskirts of Addis Ababa,^41,55^ where physical access to services was the most acute barrier to vaccination for underserved families. After establishing community-based outreach services, some ZD caregivers still faced additional challenges, including sociocultural isolation, language discordance, and fears of FLHW judgement for home deliveries. Mobilization strategies were adjusted, including expanded participation of community members with shared linguistic and cultural backgrounds.

##### Maintaining gender-intentionality throughout expanded insights about the role of gender and non-vaccination

Most ZDLA teams (7/8) reported that consistently applying a gender lens throughout data collection and analysis shed light on previously underrecognized gender barriers to vaccination, such as how gendered factors operate through women’s individual agency, intrahousehold dynamics, social norms, and health system operations. However, for several teams, gaining this clarity often involved iteratively with ZD caregivers and FLHWs. For example, in Kano, Nigeria, low male involvement in immunization had been viewed as the main reason why ZD mothers lacked ‘permission’ to seek vaccination.^47^ After the ZDLA team began conducting house-to-house visits for male engagement and providing outreach services for household with low geographic access, they learned that bringing services closer to home also could reduce gender-related barriers for women: *“Outreach services are helpful. I can take my child without needing my husband’s permission since it’s within the community.” –ZD mother, Kano, Nigeria.* This led the team to treat restrictions on women’s mobility as a physical access constraint, akin to living far from a facility, and to prioritize outreach for households where either applied.

#### Team-reported challenges in implementing LxD-informed drivers practices

Four main themes emerged across ZDLA team reflections about challenges associated with implementing LxD-informed drivers practices. First, most teams (7/8) experienced some initial difficulties around finding and engaging with ZD families to participate in KIIs, FGDs, and/or HCD workshops. In many cases, such challenges occurred because ZD households were absent from facility records or geographically dispersed. In other cases, competing priorities, low trust in the vaccination program, and/or prior experiences of marginalization presented barriers to ZD caregiver participation. Adaptations included partnering with trusted CHWs or community members to support connections with ZD caregivers and onward engagement.

Second, several ZDLA teams (5/8) reported challenges in ensuring ZD caregivers felt comfortable participating candidly in HCD workshops and RCA exercises—particularly around sensitive topics and in the presence of power differences among participants. In response, many teams sought to strengthen HCD-specific skills, such as empathy-building and facilitation, to promote safe, inclusionary settings for ZD families and FLHWs.

Third, all ZDLA teams (8/8) pointed to high demands on people-time to triangulate perspectives, multiple data types and sources (e.g., routine system data), and conduct participatory RCAs, which at times involved multiple iterations. In response, teams used structured tools such as and journey mapping to organize and compare inputs across groups, and embedded lighter-touch inquiry within implementation touchpoints (e.g., KIIs and FGDs alongside review meetings) to ease data collection burdens. Nonetheless, ZDLA teams reported that LxD drivers work was time-intensive—especially when teams were active in multiple locations throughout a country.

Fourth, all ZDLA teams (8/8) experienced initial challenges in characterizing gender-related barriers to vaccination, namely because examining factors like intrahousehold dynamics, caregiver agency, and unintended consequences were not standard practices in most settings. Teams subsequently worked with gender experts, used in-line gender prompts within initial and ongoing data collection tools, and applied skilled facilitation of sensitive topics—all of which were viewed as supporting improved understanding of gendered barriers.

## Discussion

### Summary

This multi-country synthesis reflects key insights about drivers and root causes of ZD across subnational locations in six countries, as well as lessons learned from implementing LxD-informed practices to identifying and addressing barriers to vaccination. Across ZDLA sites, common drivers of ZD included concerns about common side effects, large indirect costs of seeking or managing vaccination, gaps in FLHW support or training, and prior negative experiences within the health system. While many of these challenges were already known at a broader level, LxD practices helped to identify their root causes, clarify why some problems had persisted, and in some cases, reframe what the actual barriers to vaccination were. Directly elevating the experiences of ZD caregivers, FLHWs, community members, and EPI managers— through evidence triangulation, participatory RCAs, and revisiting drivers throughout intervention implementation—supported moving beyond surface-level problem identification and adapting interventions as that understanding changed over time. Altogether, these findings suggest that a motivating premise of ZDLA may be true: at present, nationally-driven, largely quantitative situational analyses do not reflect locally-relevant root causes of non-vaccination, and thus likely miss important entry points for intervention. LxD practices appear to offer a means to bridge such gaps in programmatic understanding and action, in general and particularly for underserved communities.

### Implications for current RI evidence and practices

Findings from ZDLA carry implications for how immunization programs, partners, and funders can further improve identifying—and addressing—key barriers to vaccination. First, concerns about post-vaccination side effects like fever and associated consequences for households was a common driver of ZD across sites. For most settings, person-centered counseling on side-effect management across RI service delivery functions—from mobilization to sessions and aftercare— does not consistently occur;^57^ furthermore, free post-vaccination care is not a commonplace policy or practice in many countries. Such gaps highlight a need to strengthen side-effect counseling and management into standard RI practices and FLHW training, in general and distinct from typical AEFI surveillance infrastructure and response operations (e.g., coordinated communications and engagement activities following adverse events^58^). First steps could involve bolstering guidelines and applied trainings, including effectively communicating side-effect expectations and managing common symptoms. In parallel, reducing—or removing—associated fees for providing paracetamol or other low-cost management options would mitigate further concerns about direct and indirect costs of management. Recent studies suggest relatively modest costs associated with providing side-effect support,^76^ highlighting a promising area for reducing caregiver-experienced vaccination challenges.

Second, low proximity to vaccination services rarely was the sole reason why children remained ZD—directly countering the notion that ‘reaching’ ZD families is an adequate programmatic goal. ZD families residing near facilities or outreach sites still faced multiple barriers that resulted in low functional access to vaccination (e.g., poor alignment of session timing relative to their family routines). Our findings suggest catchment-area residence or travel time metrics are necessary but insufficient proxies to reflect meaningful functional access to vaccination services.^60^ As illustrated by ZDLA teams and elsewhere,^38^ making vaccination more convenient for caregivers—and adapting service delivery modalities and logistics as their needs change—are considered critical levers to increasing vaccination. Going forward, RI programs could benefit revisiting how they define service access: not just their existence and if sessions happened as planned, but also when, where, and how services are provided. In tandem, incorporating caregiver preferences as inputs into session planning and management processes could help promote greater service uptake.

Third, non-vaccination often followed negative experiences with RI services or the broader health system. Inconsistent session availability, long wait times, perceived disrespect from providers, and insufficient counseling contributed to caregivers disengaging from RI services, and in some cases, from the public sector altogether. In several ZDLA sites, FLHWs reported pressures associated with system performance metrics and coverage targets, which had cascading effects on how they interacted with patients. Accordingly, more durably improving service experience likely involves system-level shifts—such as treating service experience as a measurable RI program and elevating caregiver feedback into regular review cycles. First steps could involve leveraging existing data on service experience (e.g., surveys including BeSD questions on satisfaction with vaccination services and factors that contributed to non-satisfactory services^56^), as well as considering indicators from established service experience guides.^61^ Embedding light-touch monitoring indicators for service experience into routine health system and social service contacts, either through rapid quantitative or qualitative inquiry,^62–64^ also could reflect key client needs without increasing data burdens. Nonetheless, better understanding how to routinely collect—and act on—service experience data within RI programs remains an area for further implementation research.

Fourth, gendered barriers to vaccination occurred across ZDLA sites and driver domains, spanning from side effects concerns—where inequitable caregiving burdens and concerns about household conflict affected whether caregivers sought vaccination—to constraints faced by female FHLWs. Furthermore, ZDLA teams identified multiple ways where the health system could promote greater gender-responsiveness, such as engaging with all household members about vaccination counseling, or adjusting session timing, location, and modalities to better meet realities faced by women caregivers. None of these insights are new, as demonstrated by reviews synthesizing gendered barriers to vaccination^30,31^ and several published reports, guidelines, and tools to promote gender-responsiveness in RI programming.^65–67^ Rather, the larger obstacles to change may stem from political or system constraints rather than existing technical evidence and tools^68,69^— especially if routine EPI monitoring, assessment, and planning activities do not consider caregiver agency, time, and mobility restrictions as equally important access barriers to vaccination services as session availability. Treating gendered factors as equally important to more conventional RI performance metrics may take time in some contexts; however, the sooner RI programs view addressing gendered factors as part of their broader strategies to improve vaccination uptake, the faster many barriers to seeking services may fall.

Finally, while several drivers of ZD were experienced as localized, why they remained barriers to vaccination was not context-specific. Instead, their persistence across contexts reflected longstanding disconnects between what evidence health system actors use for program decision-making and the realities that caregivers and FHLWs experience. The absence of direct, regular engagement with either group perpetuates cycles of viewing some caregiver challenges as unchangeable (e.g. “cultural beliefs” or “illiteracy” as reasons for non-vaccination) and FLHW difficulties as inherent flaws (e.g., “lacks motivation”, “unskilled”) rather than revisiting concrete actions that health systems could take to better address their needs. One-off—or even annual—situational analyses are unlikely to durably improve how health systems recognize and respond to emergent challenges. Rather, catalyzing system-level improvements necessitates more routine mechanisms for identifying and responding vaccination barriers, and doing so in ways that regularly inform RI program design and adaptation.

### Beyond ZDLA: considerations for applying LxD practices to improve drivers assessments

ZDLA teams highlighted several areas where LxD-informed drivers practices benefited their work, as well as challenges experienced. In combination, these insights reflect opportunities for improving drivers assessments going forward; however, further implementation research would be necessary to better understand resource needs and system capacities to scale—and sustain— such practices beyond ZDLA settings.

Identifying ways to integrate participatory, locally-led RCAs into routine processes would likely augment RI program responsiveness and foster greater trust and collaboration with the communities they serve.^70^ Annual microplanning processes typically include local situational assessments and RCAs;^33,36^ in practice, however, such processes can be treated as box-checking exercises, and they rarely directly involve perspectives from caregivers, community leaders, or FLHWs. Lessons from ZDLA suggest that incorporating these perspectives into routine processes may surface underrecognized barriers to vaccination; strengthen critical microplanning inputs (e.g., identifying previously unmapped settlements); facilitate faster and more targeted adaptations to RI activities; and build community trust in RI programs.^72^ Yet how to effectively embed key LxD practices under routine conditions—and at what cost—remains less clear.

Global guidelines and corresponding tools provide foundations for regular situational analyses,^32^ including modules for supply-side performance and process metrics as well as those focused more on demand and access to services.^32^ As highlighted by ZDLA teams, strengthening connections between traditionally separated ‘supply- and demand-side’ factors could in turn improve RCAs and subsequent programming. Recent guides offer stronger through-lines between the demand- and supply-side determinants, especially through the operationalization of service experience.^61,63^ However, constraints related to data linkages (e.g., linking caregiver views about vaccination to associated facility- or outreach-based attributes and service quality) and onward causal analyses persist. Advances in statistical modeling approaches and large-language models can help bridge some of these challenges,^19^ while initiatives conducting more rapid cycles of mixed-methods data collection and analysis are gaining traction.^62,63^ Ultimately, meaningfully strengthening root cause insights involves moving away from primary data collection that is exclusively focused on quantitative indicators. Including more free-text responses in surveys is a starting place, though their inclusion alone is unlikely to provide the depth or breath of actionable insights garnered through more participatory RCAs and structured dialogues. As a result, accelerating progress in addressing root causes of non-vaccination—in general and certainly at local levels—hinges on elevating the value of qualitative data from caregivers and FLHWs alongside quantitative RI program indicators.

### Limitations

This multi-country synthesis is subject to several limitations. First, ZDLA teams differed in how they conducted LxD-informed drivers assessments, both in their implementation and onward documentation (pp 2-13 in the supplementary appendix). For instance, some ZDLA teams conducted more primary data collection and RCAs during initial drivers assessment, while others used lighter-touch triangulation approaches and expanded insights during intervention co-design workshops. Teams also reported variable levels of detail, all of which may affect strict comparability across ZDLA sites.

Second, differences across subnational data sources—both qualitative and quantitative—likely affected how driver themes were identified and reported by ZDLA teams. Participant composition frequently differed across ZDLA sites for qualitative data collection, which in turn shaped the content and breadth of insights gained. For example, contexts where extensive qualitative data collection occurred with ZD caregivers and community members offered a strong understanding of their specific needs but at times gave less visibility into system-level RI program challenges. In cases where a wider range of caregivers were included without distinguishing their children’s vaccination status (i.e., families with ZD children, as well as those who were partially- or fully vaccinated), pinpointing ZD-specific needs was more limited. Quantitative data sources varied in geographic granularity, timing of data collection (as early as 2021), types of health system data used (e.g., DHIS2 *versus* facility assessments), and household survey designs (i.e., sampling, representativeness, question types, response options). Efforts were made to reconcile differing indicators and cross-check synthesized driver themes with ZDLA teams; nonetheless, some identified variations may reflect data differences rather than true contrasts in experienced barriers.

Third, site selection and interventions included for in-depth LxD learning also may influence overall patterns of driver insights. Some teams prioritized contextual diversity for ZDLA implementation, while others included multiple sites from the same subnational area (pp 2-13 in the supplementary appendix). Given short intervention implementation windows for most ZDLA teams (i.e., 6-12 months), prioritized drivers likely skewed toward those that were more immediately tractable to address—such as caregiver or community-experienced barriers to vaccination rather than larger system-side changes. Consequently, insights gained from iterative driver inquiry may similarly be skewed.^38^

Finally, driver coding and multi-country syntheses were conducted by two individuals from the Global North, without the lived experience of those residing in ZDLA sites. Multiple rounds of review and revision with ZD teams and partners supported interpretation and strengthened reflections of local realities. Furthermore, both analysts worked collaboratively with ZDLA teams throughout each stage of work, from initial drivers assessments to intervention co-design and iterative implementation. Despite these mitigation strategies, the potential for unconscious bias remains.

## Conclusion

Across 26 subnational sites in six countries, ZD rarely resulted from low awareness or access to services alone. Non-vaccination often was the outcome of compounding barriers to vaccination spanning intent, access, readiness, and service delivery—experienced by ZD caregivers and FLHWs alike. Conventional situational analyses, as currently implemented, are unlikely to accelerate progress in reducing ZD. Reorienting how drivers and causes of ZD are understood— and acted upon—by RI programs could lay the groundwork for improving immunization outcomes globally.

## Data Availability

All data produced in the present study are available upon reasonable request to the authors.

## Acknowledgements

We are grateful to the caregivers, families, frontline health workers, community members, EPI program staff, government officials, and full range of individuals and organizations that made the work conducted as part of the broader Zero-Dose Learning Agenda (ZDLA) initiative possible. Your time, energy, and dedication to person-centered programming and continuous improvement are the cornerstones to all knowledge gained, lessons learned, and impact achieved. We thank Gloria Ikilezi, currently of Exemplars in Global Health at the Gates Foundation, for her leadership and support throughout the implementation of ZDLA. We appreciate strategic and technical inputs provided by countless individuals over the course of ZDLA, including but not limited to colleagues at the Gates Foundation (Molly Abbruzzese, Mike Brison, Frank DelPizzo, Katie Maloney, Nahad Sadr-Azodi, Jessica Shearer, Katie Stahley, Bhupendra Tripathi, Keiko Valente, Kelsey Vanhee, Chris Wolff, Liya Wondwossen, and Yusuf Yusufari) and Global Center for Gender Equality (Natasha Brownlee and Elizabeth Katz).

## Author contributions

NF: Conceptualization, Data curation, Formal analysis, Investigation, Methodology, Project administration, Validation, Visualization, Writing – original draft, Writing – review & editing; PYL: Conceptualization, Data curation, Formal analysis, Investigation, Methodology, Project administration, Supervision, Visualization, Writing – original draft, Writing – review & editing; BTA: Conceptualization, Investigation, Methodology, Project administration, Supervision, Validation, Writing – review & editing; AAd: Supervision, Writing – review & editing; TA: Conceptualization, Formal analysis, Funding acquisition, Investigation, Methodology, Project administration, Resources, Validation, Visualization; RA: Data curation, Formal analysis, Investigation, Methodology, Project administration, Writing – original draft, Writing – review & editing; DA: Conceptualization, Funding acquisition, Supervision; AAg: Conceptualization, Investigation, Methodology, Project administration, Supervision, Validation, Writing – review & editing; HAA: Methodology, Writing – original draft, Writing – review & editing; MAh: Data curation, Formal analysis, Investigation, Supervision; HBA: Conceptualization, Formal analysis, Investigation, Methodology, Project administration, Supervision, Writing – review & editing; MAm: Data curation, Formal analysis, Investigation, Methodology, Resources, Software, Supervision, Validation, Visualization, Writing – original draft, Writing – review & editing; JA: Funding acquisition, Project administration, Writing – review & editing; RBB: Conceptualization, Data curation, Formal analysis, Funding acquisition, Investigation, Methodology, Project administration, Writing – review & editing; RB: Conceptualization, Methodology, Project administration, Supervision, Writing – review & editing; MC: Formal analysis, Methodology, Software, Visualization, Writing – original draft, Writing – review & editing; KKC: Formal analysis, Methodology, Project administration, Visualization, Writing – review & editing; SKD: Investigation, Project administration, Supervision; HBD: Conceptualization, Data curation, Formal analysis, Methodology, Supervision, Validation, Writing – original draft; TAD: Data curation, Investigation, Supervision, Validation, Writing – review & editing; DD: Conceptualization, Formal analysis, Investigation, Methodology, Project administration, Writing – review & editing; FE: Formal analysis, Investigation, Methodology, Project administration, Resources, Supervision, Validation, Writing – review & editing; OF: Project administration, Supervision, Writing – review & editing; AF: Data curation, Formal analysis, Investigation, Methodology, Project administration, Resources, Validation, Visualization, Writing – review & editing; PF: Conceptualization, Methodology, Project administration, Supervision; JCG: Conceptualization, Investigation, Methodology, Project administration, Supervision, Validation, Writing – review & editing; UH: Data curation, Formal analysis, Methodology, Resources, Supervision, Validation, Visualization; JH: Conceptualization, Formal analysis, Funding acquisition, Methodology, Supervision; AAJ: Project administration, Supervision; ANJ: Conceptualization, Formal analysis, Methodology, Supervision, Visualization, Writing – review & editing; AJ: Investigation, Writing – review & editing; YMK: Conceptualization, Investigation, Project administration, Supervision; AK: Writing – review & editing; MK: Data curation, Formal analysis, Investigation, Project administration, Resources, Supervision, Validation, Writing – review & editing; HQK: Conceptualization, Formal analysis, Investigation, Methodology, Project administration, Writing – review & editing; MAMK: Data curation, Formal analysis, Investigation, Methodology, Resources, Software, Supervision, Validation, Visualization, Writing – original draft, Writing – review & editing; OLL: Data curation, Formal analysis; DM: Methodology, Project administration, Supervision, Validation, Writing – review & editing; IAN: Conceptualization, Data curation, Formal analysis, Methodology, Resources, Supervision, Validation, Visualization, Writing – original draft, Writing – review & editing; OLN: Data curation, Formal analysis, Investigation; CO: Data curation, Validation, Writing – review & editing; TO: Conceptualization, Project administration, Supervision; SO: Conceptualization, Data curation, Formal analysis, Investigation, Methodology, Project administration, Supervision, Visualization, Writing – original draft, Writing – review & editing; ATR: Methodology, Project administration, Supervision, Validation, Visualization, Writing – review & editing; MR: Data curation, Formal analysis, Investigation, Methodology, Project administration, Resources, Validation, Visualization, Writing – original draft, Writing – review & editing; AR: Conceptualization, Formal analysis, Methodology, Writing – review & editing; MTR: Supervision, Writing – review & editing; ASaa: Conceptualization, Funding acquisition, Methodology, Supervision, Validation, Writing – review & editing; ASai: Investigation, Supervision, Writing – review & editing; MS: Conceptualization, Formal analysis, Investigation, Project administration, Supervision, Visualization; JS: Conceptualization, Methodology, Project administration, Resources, Supervision, Validation, Writing – review & editing; VShah: Conceptualization, Data curation, Formal analysis, Funding acquisition, Investigation, Methodology, Project administration, Supervision, Validation, Visualization, Writing – review & editing; VShar: Conceptualization, Data curation, Investigation, Methodology, Project administration, Supervision, Validation, Writing – original draft; ASh: Conceptualization, Investigation, Methodology, Validation, Visualization, Writing – original draft, Writing – review & editing; SS: Conceptualization, Methodology, Supervision, Writing – review & editing; GT: Conceptualization, Methodology, Writing – review & editing; CTB: Data curation, Funding acquisition, Methodology, Supervision, Visualization, Writing – review & editing; NT: Conceptualization, Data curation, Formal analysis, Methodology, Supervision, Validation, Visualization, Writing – original draft, Writing – review & editing; YT: Conceptualization, Data curation, Formal analysis, Investigation, Methodology, Supervision, Validation, Visualization, Writing – review & editing; DT: Conceptualization, Formal analysis, Funding acquisition, Project administration, Visualization, Writing – review & editing; FAW: Conceptualization, Data curation, Formal analysis, Investigation, Methodology, Writing – review & editing; TMW: Project administration, Supervision; TKR: Conceptualization, Methodology, Supervision, Writing – review & editing.

## Declaration of AI Use

No AI tools were used in the analysis of cross-country insights, interpretation of results, generation of figures or tables, or the writing of this manuscript. Claude was used to generate initial lists of co-author affiliations, contributions, funding statements, and competing interests as reported by all co-authors. Lead authors (NF and PYL) then reviewed all outputs against originally provided information and made manual adjustments as needed.

