## Supplementary appendix for "Understanding drivers of zero-dose through learn-by-doing: a thematic synthesis of findings across subnational locations in DRC, Ethiopia, India, Kenya, Nigeria, and Pakistan" (from another version of this preprint: version 1, 2026-12-07)

#### Table of contents



| | Page |
| --- | --- |
| **Methodological summaries of ZDLA team drivers assessment approaches** | **2-13** |
| Democratic Republic of the Congo (DRC) | 2-3 |
| Ethiopia | 3-5 |
| India | 5-9 |
| Kenya | 9-10 |
| Nigeria | 11-12 |
| Pakistan | 12-13 |
| **Tables and figures** | **14-25** |
| Supplementary table 1. Summaries of quantitative data sources, analysis steps, and methodological considerations for ZD caregiver perspectives and experiences, by ZDLA team | 14-16 |
| Supplementary table 2. Examples of LxD drivers learning prompts used during ZDLA implementation | 17 |
| Supplementary table 3. EGH Vaccine Delivery Framework domain, sub-domain, and component driver themes used for ZDLA | 18-19 |
| Supplementary table 4. Detailed ethical considerations for each ZDLA team | 20 |
| Supplementary figure 1. Gendered drivers of ZD across ZDLA sites by EGH domains | 21 |
| Supplementary figure 2. Examples of how drivers of ZD varied across and within countries | 22 |
| Supplementary figure 3. Examples of triangulated quantitative and qualitative evidence around indirect costs of vaccination and its role in ZD across ZDLA sites | 23 |
| Supplementary figure 4. Examples of triangulated quantitative and qualitative evidence around poor service experience and its role in ZD across ZDLA sites | 24 |
| **References** | **25-28** |

### Methodological summaries of ZDLA team drivers assessment approaches

LxD-informed drivers assessment approaches used by ZDLA teams are summarized, by country, in the sections that follow. Further detail can be found elsewhere, as reported by ZDLA teams,[1–14] while Supplementary table 1 describes quantitative sources and methodological considerations for estimates included in the present manuscript. All organizational identifiers have been redacted for peer review purposes and are reported in brackets (e.g., “[DRC ZDLA team”])

#### Democratic Republic of the Congo (DRC)

##### Implementing team and key actors involved in ZDLA

[DRC ZDLA team] was the primary ZDLA implementing team in DRC. Beyond the immediate implementing team, ZD caregivers, community health worker (CHW) representatives, vaccinators, health facility staff, community leaders and religious leaders, essential program on immunization (EPI) nurses, health zone managers were directly involved in intervention co-design; and health facility staff implemented interventions, with a User Advisory Group (UAG) including mix of community members and health systems stakeholder of individuals involved in co-design actively participating as part of continuous review and adaptation processes.

##### Setting

ZDLA implementation took place in Tshopo province and four health zones (HZs) within Tshopo, of which were selected on the basis of zero-dose (ZD) prevalence (per Enquête de Couverture Vaccinale [ECV] survey estimates from 2021-2023[15–17]); performance metrics from DHIS2 and primary drivers of ZD on the basis of quantitative WHO Behavioural and Social Drivers (BeSD) indicators from ECV surveys, and considerations related to security and accessibility. Selected implementation sites within the four HZs were as follows: 1) Wandugu Area de Santé (AS) in Kabondo HZ; 2) Kilanga AS in Makiso HZ; 3) Bandjwade AS in Bengamisa HZ; and 4) Yalikina AS in Isangi HZ.

##### Initial drivers assessment

[DRC ZDLA team] used a mixed-methods approach to collate secondary data and conduct primary data collection across the four HZs, followed by participatory root cause analyses (RCAs) and syntheses. Formative work on initial drivers assessments took place from January 2024 through December 2024.

***Data collation and collection.*** Secondary data included the following quantitative sources: 1) ECV 2021-2023 surveys, from which BeSD measures for ZD caregivers were assessed; 2) routine program data from DHIS2, from which system indicators such as Penta1 doses or session completion were calculated; and 3) estimates of travel time to health facilities estimated using a geolocated facility list derived from DHIS2,[18] Mashako Plan supervision data, and the ECV facility survey. [DRC ZDLA team] conducted qualitative primary data collection in two phases:

- Phase 1 comprised of 14 focus group discussions (FGDs) with ZD mothers and other caregivers, 49 key informant interviews (KIIs), and 4 co-creation workshops with the primary aim of characterizing drivers of ZD.
- Phase 2 comprised of 72 KIIs, including XYZ. Four additional co-creation workshops were conducted with ZD mothers and fathers, frontline health workers (FHLWs, i.e., community health workers and vaccinators), and religious leaders, deploying HCD tools like Rose-Bud-Thorn[19] and ‘5 Whys’[20] to support participatory RCAs.

***Syntheses and documentation.*** Outputs from collated quantitative data, collected qualitative data, and co-creation workshops were triangulated and synthesized by [the DRC ZDLA team], drawing from the UNICEF Journey to Health & Immunization Framework[17] and EGH Vaccine Delivery Framework (Supplementary table 3)[19,20] to organize insights. Documentation outputs included co-creation workshop reports, ZDLA site-level learning summaries, RCA notes, Excel-based monitoring tools, slide decks, a final report detailing initial drivers insights.[2]

##### Ongoing drivers assessments

[DRC ZDLA team] conducted ongoing drivers assessments using quantitative and qualitative data regularly collated and analyzed during intervention implementation (December 2024 through November 2025]. The team then examined how these insights differed or changed from their initial drivers work, reflecting on prompts like “What did you learn about the drivers, including gender?” on at least a quarterly basis.

***Data collation and collection.*** Quantitative data came from DHIS2 (e.g., Penta1 doses delivered, facility registers and private facility birth lists, and intervention dashboards (e.g., number of vaccinations with CHW follow-up visits). Qualitative data on ongoing drivers and implementation facilitators and barriers were collected by implementing staff via through after-action reviews during existing facility-based and health zone-level data review meetings and in UAG meetings reflecting perspectives of FLHWs and caregivers.

***Syntheses and documentation.*** [DRC ZDLA team] conducted iterative Plan-Do-Study-Act (PDSA) cycles and after-action reviews (AARs) to collaboratively assess intervention progress, identify key challenges and needs, and prioritize actions going forward. Light-touch RCAs and syntheses were conducted by [DRC ZDLA team] following these PDSA cycles. [DRC ZDLA team] documented these insights through weekly and monthly monitoring files, AAR notes, narrative implementation reports for each ZDLA site/intervention, and a final report about overall ZDLA implementation.[2]

#### Ethiopia

##### Implementing team and key actors involved in ZDLA

[Ethiopia ZDLA team] was the primary ZDLA implementing team in Ethiopia. Beyond the immediate implementing team, several immunization actors were directly involved in participatory RCAs and intervention co-design:[23] health system representatives at national, regional, zonal, woreda, and facility levels; FLHWs (including health extension workers); community representatives (e.g., religious leaders, kebele/ketan leaders, clan leaders, cultural leaders like Abba Gadaa /Hadha sinqe); and ZD caregivers (both mothers and fathers). The following groups were directly involved in intervention implementation:[5] health center staff, EPI program managers, and community representatives (all ZDLA sites); religious leaders, cultural leaders, and/or traditional healers (Agarfa sites); and ZD mothers and fathers (Haruka site).

#### Setting

ZDLA implementation took place in three regions (Addis Ababa, Afar, and Oromia), with one woreda selected per region: Woreda 14 in Nifas Silk Lafto sub-city (Addis Ababa); Haruka in Zone 3 (Afar); and Agarfa in Bale zone (Oromia). These locations were purposively selected on the basis of several factors,[5,24] including high estimated number of ZD children, absence of concurrent ZD-focused interventions, and distinct contextual settings viewed as higher risk for ZD in Ethiopia (i.e., urban slums, pastoralist communities, agrarian areas). In the case of Woreda 14, selection occurred in collaboration with the Regional Health Bureau.

#### Initial drivers assessment

[Ethiopia ZDLA team] used a mixed-methods approach to collate secondary data and conduct primary data collection across the three woredas involved in ZDLA. Formative work on initial drivers assessments occurred from June to August 2024 in Addis Ababa, and August 2024 to March 2025 for the other two ZDLA sites in Afar and Oromia.

***Data collation and collection.*** Secondary data included 2022 mixed-methods analyses focused on ZD and under-immunized (UI) children in under-served and special populations (e.g., conflict-affected areas),[25,26] and the 2023 National Immunization Program Evaluation 2023.[27] To better understand local drivers and root causes of ZD, [Ethiopia ZDLA team] conducted primary quantitative and qualitative data collection.

Quantitative data collection involved household surveys and health facility assessments (HFAs), as developed and implemented by the [Ethiopia ZDLA team]. Supplementary table 1 summarizes attributes for the household survey, which included questions on key sociodemographic variables, BeSD measures, and caregiver-reported reasons for non-vaccination. The HFAs focused on cross-sectional metrics for facility readiness and capacity for providing routine immunization (e.g., vaccine stocks and supplies, recent session completion rates); facility samples included 2 health centers (HCs) adjacent to Woreda 14, and 9 facilities in Haruka and Agarfa each.

Qualitative data collection involved in-depth interviews (IDIs), KIIs, and FGDs among 5-6 key immunization actors: 1) ZD mothers; 2) ZD fathers; 3) frontline health workers (FHLWs); 4) EPI managers; 5) community representatives (e.g., traditional healers); and 6) religious leaders. Across the three woredas, a total 22 IDIs, 39 KIIs, and 21 FGDs occurred.[24]

Based on these data, [the Ethiopia ZDLA team] developed journey maps for each group of immunization actors,[19] and further validated insights, prioritized themes, and conducted participatory RCAs through HCD workshops;[23] for the latter, the ‘5 Whys’ technique[20] was a primary means for examining root causes by each group. Qualitative data analysis was conducted using Miro.

***Syntheses and documentation.*** Secondary data and primary data were triangulated and synthesized by [the Ethiopia ZDLA team], drawing from the Vaccine Delivery Framework (Supplementary table 3)[21,22] to organize insights. Documentation outputs included Excel-based synthesis files, quantitative data tabulations, synthesized qualitative themes and quotations, presentation-based narratives, and a final report detailing initial drivers insights.[24]

##### Ongoing drivers assessments

[The Ethiopia ZDLA team] conducted ongoing drivers assessments using largely qualitative data during intervention implementation (i.e., January 2025 through December 2025 for Addis Ababa; July 2025 through December 2025 for Haruka and Agarfa). Exit interviews, IDIs, and FGDs were typically comprised of intended beneficiaries of implemented interventions (e.g., ZD mothers and ZD fathers for a gender-matched support group focused on side-effect management in Haruka[4]), and generally occurred monthly. UAGs or technical working groups (TWGs) comprised of both implementers (e.g., FLHWs), caregivers, and community leaders met on a monthly basis to review intervention progress, key challenges and needs, and adaptations for the future. UAG/TWG meeting served as main platform through which drivers and root causes of ZD were regularly revisited. Lastly, [the Ethiopia ZDLA team] conducted a more formal AAR for each woreda mid-way through intervention implementation, gathering a wide range of immunization actors, including EPI managers and government officials. For Addis Ababa, this AAR led to a more extensive reexamination of drivers and root causes of ZD, as detailed elsewhere.[3] The [Ethiopia ZDLA team] documented these insights through an Excel-based change log, monthly presentation-based narratives, and a final report about overall ZDLA implementation.[5]

### India

Three different ZDLA implementing teams were active in India: 1) [India ZDLA team 1]; 2) [India ZDLA team 2]; and 3) [India ZDLA team 3]. Each of their LxD-informed driver assessment approaches are summarized below; more detail and comparisons can be found elsewhere.[8–10]

#### [India ZDLA team 1]

##### Implementing team and key actors involved in ZDLA

Beyond the immediate implementing team, several immunization actors were directly involved in participatory RCAs and intervention co-design:[28] FLHWs (i.e., community health officers [CHOs], auxiliary nurse-midwives [ANMs], Accredited Social Health Activists [ASHAs]), Anganwadi workers [AWWs]) and health program officials (i.e., block and district officials). The following groups were directly involved in intervention implementation:[29] Ayushman

Arogya Mandir (AAM) teams at sub-centers (SCs), inclusive of CHOs, ANMs, ASHAs, and AWWs. Block officials participated in regular reviews of identified barriers as part of community-level review meetings (i.e., C+AAA meetings, which aim to support coordination across ANMs, ASHAs, and AWWs).

#### Setting

ZDLA implementation took place in four blocks in Uttar Pradesh (UP), India, as selected from four districts (in parentheses): 1) Manda (Prayagraji); 2) Baberu (Banda); 3) Ambiapur (Budaun); and 4) Rampur Maniharan (Saharanpur). ZDLA site selection occurred on the basis of several vaccination indicators (e.g., ZD estimates, under-vaccination metrics, and fully-immunized child [FIC] measures) and feedback from the state EPI officer.

#### Initial drivers assessment

[India ZDLA team 1] used a mixed-methods approach to collate secondary data and conduct qualitative interviews across ZDLA sites. Formative work on initial drivers assessments took place from January 2024 to July 2024.[30]

***Data collation and collection.*** Secondary data included the following sources: Rapid Assessment Survey (RAS) 2021 and Cohort Study 2022-2023;[31,32] National Family Health Survey (NFHS-5) 2019-202;1[33] and program monitoring data spanning 2020-2024. [The India ZDLA team 1] conducted 54 IDIs with ZD mothers (~15 IDIs per ZDLA site), as well as KIIs with FLHWs and block- and district-level officials. They also worked with ASHAs to examine ASHA records of eligible children and service delivery.

***Syntheses and documentation.*** Outputs from collated quantitative data and collected qualitative data were triangulated and synthesized by [the India ZDLA team 1], drawing from the EGH Vaccine Delivery Framework (Supplementary table 3)[21,22] to organize insights. Documentation outputs included Excel-based synthesis files, quantitative data tabulations, and a final report detailing initial drivers insights.[30]

#### Ongoing drivers assessments

[India ZDLA team 1] conducted ongoing drivers assessments using qualitative and quantitative data collected through two main tools: Opportunity Gap Analysis (OGA) tool and the RCA-Based Planning & Tracking tool. These two tools also supported FLHWs as they implemented tailored interventions to address key barriers to vaccination at the household level. In addition, [India ZDLA team 1] participated in monthly reviews as part of C+AAA meetings, during which FLHWs discussed identified barriers to vaccination and probed root causes with AAM team members. [India ZDLA team 1] regularly collated and analyzed shared insights during intervention implementation (January 2025 through November 2025). The team then examined how these insights differed or changed from their initial drivers work, reflecting on prompts like “What did you learn about the drivers, including gender?” on at least a quarterly basis. The [India ZDLA team 1] documented these insights through an Excel-based change log, ASHA case narratives, and a final report about overall ZDLA implementation.[29]

### [India ZDLA team 2]

#### Implementing team and key actors involved in ZDLA

Beyond the immediate implementing team, UAG members were directly involved in intervention co-design and monthly review meetings during intervention implementation. UAG members included caregivers, community influencers, FLHWs, healthcare providers, and EPI officials. FLHWs were the primary intervention implementers, with support from training and implementation support from the [India ZDLA team 2]. District Immunization Officers (DIOs) also were involved in intervention design and implementation.

#### Setting

ZDLA implementation took place in three districts—1 in Bihar (Nalanda) and 2 in UP (GB Nagar and Unnao)—with 2 UPHCs selected per district for a total of 6 UPHCs. ZDLA sites were selected on the basis of a weighted score of ZD children from NFHS-5 and programmatic data.[8,34]

#### Initial drivers assessment

[India ZDLA team 2] used a mixed-methods approach to collate secondary data and conduct qualitative interviews, followed by co-creation workshops to further examine drivers and root causes of ZD with key immunization groups (i.e., representatives from UAGs). Formative work on initial drivers assessments largely took place from April 2024 to July 2024, with 3 co-creation workshops—1 per district—occurring in parallel.[30]

***Data collation and collection.*** [India ZDLA team 2] conducted a desk review of existing studies, as well as quantitative analyses of programmatic data for the 3 districts. FGDs were conducted with ASHAs and ANMs (1 FGD each per UPHC), and qualitative interviews were done with ZD families ($n=53$ individual ZD mothers, fathers, and in-laws); community influencers, including religious leaders and elected representatives ($n=5$); and government officials ($n=3$, 1 per district).

***Syntheses and documentation.*** Outputs from collated quantitative data and collected qualitative data triangulated and synthesized by [the India ZDLA team 2], drawing from the UNICEF Journey to Health & Immunization Framework[19] and EGH Vaccine Delivery Framework (Supplementary table 3)[21,22] to organize insights. In collaboration with district teams, identified barriers and root causes were prioritized relative to their urgency/importance and effort required to address them. These findings were presented at co-creation workshops, during all UAG members—from ZD caregivers to government officials—reviewed insights, provided feedback, and brainstormed potential solutions for intervention. Documentation outputs included Excel-based synthesis files, quantitative data tabulations, presentation-based narratives, and a final report detailing initial drivers insights.[34]

#### Ongoing drivers assessments

[India ZDLA team 2] conducted ongoing drivers assessments through a blend of observatory visits (i.e., routine field observations and monitoring) and feedback garnered through monthly review meetings comprised of UAG members. The team also conducted an endline feedback survey ($n$=300 respondents), though these insights were largely focused on intervention experiences and perceptions. [India ZDLA team 2] regularly collated and synthesized these insights during intervention implementation (February 2025 through November 2025), examining how these insights changed from their initial drivers work and reflecting on prompts like “What did you learn about the drivers, including gender?” on at least a quarterly basis. [India ZDLA team 2] documented these insights through Excel-based change logs, presentation-based updates, and a final report about overall ZDLA implementation.[35]

#### [India ZDLA team 3]

##### Implementing team and key actors involved in ZDLA

Beyond the immediate implementing team, a wide range of community members were involved in initial intervention design (including ZD mothers, other family members, community influencers, ASHAs, and ASHA facilitators) and government stakeholders prioritized intervention prototypes. FLHWs largely implemented interventions, with district health officials actively participating as part of continuous review and adaptation processes.

##### Setting

ZDLA implementation took place in 4 districts—2 in Bihar (East and West Champaran) and 2 in UP (Lakhimpur Kheri and Maharajganj)—with select blocks and sub-centres (SCs) in each district being the primary areas for intervention implementation. These districts were selected on the basis of vaccination coverage indicators (including Penta1 and FIC estimates), 2 per state, and blocks were selected on the basis of similar vaccination measures and government stakeholder guidance.

##### Initial drivers assessment

[India ZDLA team 3] used a mixed-methods approach to collate secondary data and conduct primary data collection across districts, followed by participatory analyses and thematic syntheses. Formative work on initial drivers assessments took place from January 2024 through July 2024.

***Data collation and collection.*** Secondary data were largely quantitative, drawing from programmatic data and NFHS-5.[33] [India ZDLA team 3] also completed a structured literature review, identifying 16 studies to complement the secondary data. For primary data collection, [India ZDLA team 3] conducted qualitative interviews with 81 immunization actors at the district and block levels, as well as purposive ZD household profiling (with $n=5$ to 18 ZD households per district). The team also used participatory decision games to better understand key needs and preferences among ZD caregivers.[10,36]

***Syntheses and documentation.*** Outputs from collated quantitative data, collected qualitative data, and participatory decision games were triangulated and synthesized by [the India ZDLA team 3], drawing from behavioral economic principles, UNICEF Journey to Health & Immunization Framework,[19] and the EGH Vaccine Delivery Framework (Supplementary table

3)[21,22] to organize insights and support analyses. Documentation outputs included Excel-based synthesis files, quantitative data tabulations, district-specific mural boards, and a final report detailing initial drivers insights.[36]

##### Ongoing drivers assessments

[India ZDLA team 3] conducted ongoing drivers assessments as supported through a mixture of quantitative, qualitative, and observational data that were regularly collated and analyzed during intervention implementation (April 2025 through November 2025). Weekly supportive supervision visits with FLHWs, monthly quantitative monitoring data, and monthly FGDs with FLHWs and government officials served as the primary inputs for ongoing drivers work. The team then examined how these insights differed or changed from their initial drivers work, reflecting on prompts like “What did you learn about the drivers, including gender?” on at least a quarterly basis. [India ZDLA team 3] documented insights through Excel-based change logs, presentation-based updates, and a final report about overall ZDLA implementation.[37]

##### Complementary drivers work

[India ZDLA team 3] conducted a cross-sectional survey in UP and Bihar from March 2024 through June 2024,[38] which included ZD households as well as households with UI and fully-immunized children (FIC). While these quantitative data and corresponding archetyping analyses were not direct inputs into initial or ongoing drivers assessments, they provided further insights around intervention implementation during ZDLA and considerations for potential expansion.[10,38]

#### Kenya

##### Implementing team and key actors involved in ZDLA

[Kenya ZDLA team] was the primary ZDLA implementing team in Kenya. Beyond the immediate implementing team, ZD and UI caregivers, sub-county health management teams (SCHMTs), community health promotors (CHPs), community health assistants (CHAs), FLHWs, and community and religious leaders were directly involved in intervention co-design; SCHMT-led sub-teams, CHPs, CHAs, FLHWs, and community champions implemented interventions and actively participated in continuous review and adaptation processes.

##### Setting

ZDLA implementation took place in Rachuonyo North sub-county in Homa Bay County, and Turkana Central sub-county in Turkana County. These locations were selected on the basis of 2020-2022 DHIS2 data showing the two counties are among the five contributing the largest share of ZD children in Kenya; within each county, sub-counties were chosen with the SCHMT based on administrative records and operational feasibility.

##### Initial drivers assessment

[Kenya ZDLA team] used a mixed-methods approach to collate secondary data and conduct primary data collection across the two ZDLA sites, followed by root cause analysis, validation and prioritization workshops with users as a part of [Kenya ZDLA team]’s 4D HCD process. Formative work on initial drivers assessments took place from January 2024 through July 2024.

***Data collation and collection.*** Secondary data included the following quantitative sources: 1) DHIS2 data on vaccination doses and session completion; 2) administrative data on cold chain equipment inventory and HRH; 3) a survey conducted in 2024 by [Kenya ZDLA collaborating organization 1] in 26 sub-counties (including the study sites) of caregivers of ZD, UI, and FIC children to assess facilitators and barriers to vaccination. [Kenya ZDLA team] conducted qualitative data collection including FGDs with caregivers, CHPs, CHAs, and HCWs, followed by KIIs with fathers of ZD children, sub-county health officials, and religious and community leaders. In total 798 participants were engaged across the full study.

***Syntheses and documentation.*** Outputs from collated quantitative data, collected qualitative data, and co-creation workshops were triangulated and synthesized by [the Kenya ZDLA team], drawing from the UNICEF Journey to Health & Immunization Framework[17] and EGH Vaccine Delivery Framework (Supplementary table 3)[19,20] to organize insights. Qualitative data were organized by user group and site on a Miro whiteboard, and validation and prioritization workshops with users using HCD approaches produced “Point of View” and “How Might We” statements. Drivers were prioritized using user-rated actionability and impact, contribution to ZD, and perceived strength of evidence rated by [the Kenya ZDLA team]. Documentation outputs included root cause analyses and a final report detailing initial drivers insights.[39]

#### Ongoing drivers assessments

[Kenya ZDLA team] conducted ongoing drivers assessments using quantitative and qualitative data regularly collated and analyzed during intervention implementation (April 2025 through November 2025). The team then examined how these insights differed or changed from their initial drivers work, reflecting on prompts like “What did you learn about the drivers, including gender?” on at least a quarterly basis.

***Data collation and collection.*** Quantitative data came from routine process data and intervention-specific indicators (e.g., fathers group session attendance) and administrative data on vaccinations from outreach sessions. Qualitative data were collected through KIIs, FGDs with ZD caregivers and CHPs, CHAs, and HCWs.

***Syntheses and documentation.*** [Kenya ZDLA team] conducted iterative learning cycles and AARs to collaboratively assess intervention progress, identify key challenges and needs, and prioritize actions going forward. Collaborative reviews were conducted between two sequential implementation rounds lasting four months each, wherein [Kenya ZDLA team] alongside community representatives, MoH officials, and implementing partners reviewed implementation progress. The team then examined how these insights differed or changed from their initial drivers work, reflecting on prompts like “What did you learn about the drivers, including gender?” on at least a quarterly basis. [Kenya ZDLA team] documented these insights through Excel-based change log, and a final report about overall ZDLA implementation.[7]

### Nigeria

#### Implementing team and key actors involved in ZDLA

[Nigeria ZDLA team] was the primary ZDLA implementing team in Kano, Nigeria; however, many partners were involved in ZDLA work there. [Nigeria ZDLA collaborating organization 1] was directly involved in data collation, collection, and analysis for initial drivers assessments, as well as early co-design processes. During intervention implementation, [Nigeria ZDLA collaborating organization 2] directly collaborated with [Nigeria ZDLA team] for some intervention activities in Gabasawa Local Government Area (LGA). [Nigeria ZDLA collaborating organization 3] and [Nigeria ZDLA collaborating organization 4] also contributed to ZDLA work in Kano.

Kano State Primary Health Care Management Board (KNSPHCMB) was expressly involved in all stages of ZDLA work, as were relevant LGA and zonal health team representatives. FLHWs and volunteers were the primary intervention implementers, with the [Nigeria ZDLA team] providing training, technical support, and facilitation as needed.

#### Setting

ZDLA implementation took place in Kano State, Nigeria, with 3 ‘sentinel’ LGAs being the primary locations for implementation: Gabasawa, Gaya, and Nasarawa. A broader suite of ZD-focused activities and interventions also occurred in Kano, particularly among 15-19 priority ZD LGAs as designated by KNSPHCMB. The 3 sentinel LGAs were selected on the basis of representing different contextual settings (e.g., rural and urban) and key barriers to vaccination, as well as minimizing overlap with concurrent ZD interventions.

#### Initial drivers assessment

[Nigeria ZDLA collaborating organization 1] used a mixed-methods approach to collate secondary data and conduct primary data collection across the 3 LGAs, followed by co-creation workshops to further examine identified drivers and root causes of ZD. Formative work on initial drivers assessments took place from August 2023 through July 2024.

***Data collation and collection.*** Secondary sources included a mixture of administrative data and health system data (e.g., state and LGA budget and funding reviews, state databases on human resources for health, cold chain, DHIS2, NERICC SMS) as well as ~40 surveys and reports. Geospatial analyses quantifying travel time and distance to vaccination sites were conducted by research partners. [Nigeria ZDLA collaborating organization 1] conducted both qualitative and quantitative primary data collection. For qualitative data, ~150 KIIs or FGDs were conducted with ZD caregivers, FLHWs, LGA and state immunization actors, Kano State partners (e.g., WHO, UNICEF, Gavi, the Vaccine Alliance). For quantitative data, a ZD caregiver survey and a rapid facility assessment, inclusive of FHLW interviews, were conducted in February 2024. The ZD caregiver survey covered 19 LGAs and 1,200 ZD caregivers, while the rapid facility assessment covered 16 of those 19 LGAs and a total of 54 facilities. Both data sources included the 3 sentinel LGAs.

***Syntheses and documentation.*** Outputs from collated data and primary data collection were triangulated and synthesized by [Nigeria ZDLA collaborating organization 1] drawing from the EGH Vaccine Delivery Framework (Supplementary table 3)[21,22] to organize insights. Kano ZDLA partners then conducted participatory RCAs, via a blend of journey mapping and ‘5 Whys’ exercises,[20] at co-creation workshops held at both LGA and state levels, bringing together a range of community stakeholders (i.e., female and male caregivers, community volunteers, traditional leaders, and religious leaders) and health system actors (i.e., service providers and team members from zonal, LGA, and state health agencies). These insights were further analyzed and contributed to intervention design. For the initial drivers assessment, documentation outputs included Excel-based synthesis files, quantitative data files and tabulations, presentation-based narratives based on LGA visits, and a final report detailing initial drivers insights.[40]

##### Ongoing drivers assessments

[Nigeria ZDLA team] conducted ongoing drivers assessments largely drawing from qualitative data (e.g., FGDs and exit interviews) regularly collated and analyzed during intervention implementation (October 2024 through December 2025). Such data were typically collected as part of weekly or monthly UAG sessions, attended by representatives from key immunization actors (i.e., caregivers, volunteers, FLHWs). The team then examined how these insights differed or changed from their initial drivers work, reflecting on prompts like “What did you learn about the drivers, including gender?” on at least a quarterly basis. [Nigeria ZDLA team] documented these insights through Excel-based change log, monthly presentation-based narratives, and a final report about overall ZDLA implementation.[12]

#### Pakistan

##### Implementing team and key actors involved in ZDLA

[Pakistan ZDLA team] was the primary ZDLA implementing team in Pakistan. Female and male ZD caregivers, Lady Health Workers (LHWs), community-based vaccinators, traditional birth attendants (TBAs), unlicensed private health practitioners (PHPs), and government stakeholders were directly involved in intervention co-design and adaptation. The Sindh Expanded Programme on Immunization (EPI) and Polio Eradication Initiative (PEI) gave formal approval for ZDLA activities and were consulted on scope, participant groups, as were relevant district health leadership and district health team representatives. Traditional birth attendants (TBAs) and unlicensed health practitioners (PHPs) were the primary intervention implementers, with the [Pakistan ZDLA team] providing onboarding, training, and weekly follow-up.

##### Setting

ZDLA implementation took place in Karachi, Pakistan, in 3 Super High-Risk Union Councils (SHRUCs): Muslimabad, Islamia Colony, and Manghopir. These locations were selected on the basis of high zero-dose prevalence (12.6% to 13.4%) based on 2023 SHRUCs survey.[41]

##### Initial drivers assessment

[Pakistan ZDLA team] used a mixed-methods approach to collate secondary data and conduct primary data collection across 3 SHRUCs, followed by HCD workshops to further examine identified drivers and root causes of ZD. Formative work on initial drivers assessments took place from September 2023 through September 2024.

***Data collation and collection.*** Secondary data included a mixture of administrative and health system data (e.g., third-party monitoring and EPI supervisory app data; PEI data on ZD) as well as three rounds of TPVICS-SHRUCs survey data (2021-2023), in addition to published and grey literature on drivers of ZD. Geospatial analyses quantifying travel time to vaccination sites were conducted by [the Pakistan ZDLA team]. [Pakistan ZDLA team] conducted qualitative primary data collection across the 3 SHRUCs, including 49 KIIs with caregivers of ZD children and 7 FGDs with 42 frontline workers (EPI vaccinators, CBVs, community mobilizers, and third-party monitors).

***Syntheses and documentation.*** Outputs from collated quantitative data, collected qualitative data, and co-creation workshops were triangulated and synthesized by [the Pakistan ZDLA team], drawing from the EGH Vaccine Delivery Framework (Supplementary table 3)[19,20] to organize insights. The team then conducted RCAs via a blend of journey mapping, issue trees, and ‘5 Whys’ exercises, at eight HCD workshops held between October 2024 and May 2024, with female and male caregivers, TBAs, and PHPs, CBVs, LHWs, and EPI managers. Documentation outputs included driver and root cause analyses, HCD workshop outputs, and a final report detailing initial drivers insights.[42]

#### Ongoing drivers assessments

[Pakistan ZDLA team] conducted ongoing drivers assessments using quantitative and qualitative data regularly collated and analyzed during intervention implementation (February 2025 through November 2025). The team then examined how these insights differed or changed from their initial drivers work, reflecting on prompts like “What did you learn about the drivers, including gender?” on at least a quarterly basis.

***Data collation and collection.*** Quantitative data came from program implementation data, including tally sheets recording referrals from TBAs and PHPs, cross-matched with records from available immunization records. Qualitative data were collected through weekly in-person follow-up visits with TBs and PHPs, additional HCD touchpoints with providers and caregivers, and field observations by [Pakistan ZDLA team]

***Syntheses and documentation.*** [Pakistan ZDLA team] conducted weekly check-ins, test-and-adapt cycles, and AARs to collaboratively assess intervention progress, identify key challenges and needs, and prioritize actions going forward. Light-touch RCAs were conducted during these weekly cycles. [Pakistan ZDLA team] documented these insights through a field notes tracker, a change-log and learning tracker, and a final report about overall ZDLA implementation.[14]

### Tables and figures

**Supplementary table 1. Summaries of quantitative data sources, analysis steps, and methodological considerations for ZD caregiver perspectives and experiences, by ZDLA team.** Further detail can be found elsewhere, as reported by ZDLA teams.[1–9,11,13,14] ZD=zero-dose. ZDLA=Zero-Dose Learning Agenda. DRC=Democratic Republic of the Congo.

| Country | ZDLA team* | Quantitative data source | Summary of analysis steps | Methodological considerations | Question | Responses | Location in the manuscript |
| --- | --- | --- | --- | --- | --- | --- | --- |
| DRC | [DRC ZDLA team] | Enquête de Couverture Vaccinale (ECV) 2021-2023[15–17] | Pooled ECV surveys across 2021, 2022, and 2023<br><br>Subset to respondents with a ZD child for select health zones (HZs) in Tshopo province ($n$=4)<br><br>Calculated weighted percentages by responses | Multi-stage stratified sampling was intended to be representative at HZ the HZ-level.<br><br>While HZ sample sizes are larger with pooled approach ($n$=105 to 171 ZD caregivers), estimates may not directly correspond with ZD caregiver perspectives and experiences with vaccination during ZDLA initial drivers assessments (2023-2024). | If you have another child in the future, do you plan to agree to vaccinate them according to the Ministry of Health's recommendations?** | Yes<br>Uncertain<br>No | Figure 2 in the main manuscript |
| | | | | | Why has the child not received all the recommended vaccinations for his or her age? *Select all that apply*** | Mother too busy | Supplementary figure 3 |
| | | | | | | Long wait | Supplementary figure 4 |
| Ethiopia | [Ethiopia ZDLA team] | [Ethiopia ZDLA team] Household Survey 2024[3–5] | Subset to respondents with a ZD child<br><br>Calculated unweighted percentages by responses | Stratified two-stage cluster sampling design was originally applied for ZDLA woreda, per WHO vaccination coverage cluster survey methods;[43] for the Addis Ababa location, purposive sampling was also applied to identify more ZD households. Because survey weights were not explicitly applied, estimates are not necessarily representative at the woreda level.<br><br>Small sample sizes for each woreda ($n$=36 to 101 ZD caregivers) may further limit generalizability. | Ethiopia has a schedule of vaccines for children. Do you want your child to get none of these vaccines, some of these vaccines or all these vaccines? | All<br>Some<br>None | Figure 2 in the main manuscript |
| | | | | | If the child hasn’t received first dose of pentavalent vaccine, what was the reason for missing first dose of pentavalent vaccinations [Zero dose child]? *Select all that apply* | Lack of time to go to vaccination site | Supplementary figure 3 |
| | | | | | | Vaccinator not friendly/poor communication skill | Supplementary figure 4 |
| | | | | | | Long waiting time | |
| India | [India ZDLA team 1] | Rapid Assessment Survey (RAS) 2021[31,32] | Subset to respondents with a ZD child in select clusters (Cluster 1 and Cluster 4) | Two-stage stratified sampling occurred with blocks sampled within four programmatic clusters; as such, estimates reported here are representative at the cluster level. Three out of four total ZDLA sites were included in these clusters ($n$=1 in Cluster 1 and $n$=2 in | Reasons for not availing vaccination. *Select all that apply* | Child away from home | Supplementary figure 3 |

| **Country** | **ZDLA team*** | **Quantitative data source** | **Summary of analysis steps** | **Methodological considerations** | **Question** | **Responses** | **Location in the manuscript** |
| --- | --- | --- | --- | --- | --- | --- | --- |
| | | | Calculated percentages by responses while accounting for sampling weights | Cluster 4). Altogether, estimates reported here are not necessarily reflective of the blocks included in ZDLA.<br><br>The survey occurred 3 years prior to ZDLA, and thus estimates may not directly respond with ZD caregiver perspectives and experiences with vaccination during the ZDLA initial drivers assessment (2024).<br><br>Small sample sizes for each cluster (*n*=35 to 37 ZD caregivers) may further limit generalizability. | | | |
| | [India ZDLA team 3] | ZD profiling quantitative data collection 2024[10] | Subset to respondents with a ZD child<br><br>Calculated unweighted percentages by responses | Structured quantitative interviews were conducted with caregivers, via regularly collected house-to-house monitoring data; as such, reported estimates are not necessarily representative of a given geographic unit (i.e., district or block level).<br><br>Small sample sizes (*n*=5 to 18 ZD caregivers) further limit generalizability. | Will you get your child vaccinated? | Yes<br>Not sure<br>No | Figure 2 in the main manuscript |
| | | | | | Reasons for not availing vaccination. *Select all that apply* | The child was traveling or away from home | Supplementary figure 3 |
| | | | | | | Unfriendly behavior of HW | Supplementary figure 4 |
| Kenya | [Kenya ZDLA team] | [Kenya ZDLA collaborating organization] ZD caregiver survey 2023 | Subset to respondents with a ZD child for select counties (n=2)<br><br>Calculated unweighted percentages by responses | The survey used non-probability, quota-based purposeful sampling across selected sub-counties (n=26) to fill pre-set targets for target counties (*n*=4) and vaccination status (full, partial, ZD). These data were intended to support analytical comparisons across caregiver groups, and was not designed to support population-level estimates of a given geography.<br><br>Sample sizes for each county ranged from *n*=116 to 331. | Do you plan to vaccinate the child? | Yes, tried to but didn’t succeed<br>Yes, I plan to, just haven’t yet<br>I want to but not sure I’ll be able to<br>Not sure I want to<br>No, don’t plan/want to | Figure 2 in the main manuscript |
| | | | | | Why don’t/haven’t you fully vaccinated the child? *Select all that apply* | Could not – no time, too busy | Supplementary figure 3 |
| | | | | | | Don’t want to - my or someone else’s bad experience (e.g., made to feel unwelcome) | Supplementary figure 4 |

| Country | ZDLA team* | Quantitative data source | Summary of analysis steps | Methodological considerations | Question | Responses | Location in the manuscript |
|---|---|---|---|---|---|---|---|
| Nigeria | [Nigeria ZDLA team] | [Nigeria ZDLA collaborating organization] Kano ZD caregiver survey 2024 | Subset to respondents with a ZD child for select local government areas (LGAs) ($n$=3)<br><br>Calculated unweighted percentages by responses | Stratified non-random sampling approach likely limits the representativeness and generalizability to broader ZD populations in each of LGAs where ZDLA was implemented.<br><br>Somewhat small sample sizes ($n$=81 ZD caregivers per LGA) may further limit generalizability. | Do you want to vaccinate {ChildName} in the future? | Yes<br>It depends on the vaccine/ Unsure<br>No<br>Prefer not to answer | Figure 2 in the main manuscript |
| | | | | | What factors influence your ability to access an immunization clinic? *Select all that apply* | You had family problems (e.g., illness) | Supplementary figure 3 |
| | | | | | What challenges did you experience at the health facilities that prevented you from getting {ChildName} vaccinated? *Select all that apply* | The wait time for vaccination was too long | Supplementary figure 4 |
| | | | | | | The facility staff were rude or disrespectful | |
| Pakistan | [Pakistan ZDLA team] | 2023 Supplementary Immunization Coverage Survey in Super High Risk Union Councils of Pakistan (TPVICS-SHRUCs)[41] | Subset to respondents with a ZD child for select SHRUCS in Karachi ($n$=3)<br><br>Calculated weighted percentages by responses | Multi-stage stratified sampling was intended to be representative at the SHRUC level.<br><br>Small sample sizes of ZD caregivers for each SHRUC ($n$=10-11 ZD caregivers) may limit generalizability. | Do you want your child to get vaccinated as Pakistan vaccination schedule? | All<br>Some<br>None | Figure 2 in the main manuscript |
| | | | | | Reasons children are not fully vaccinated. *Select all that apply* | Long wait | Supplementary figure 4 |

*ZDLA teams have been de-identified for peer review, and are thus reported as “[Country ZDLA team]”.
**English translation

**Supplementary table 2. Examples of LxD drivers learning prompts used during ZDLA implementation.** LxD=learning-by-doing. ZDLA=Zero-Dose Learning Agenda.

| **LxD reflection timing** | **Examples of LxD drivers learning prompts** |
| --- | --- |
| **Pre-intervention implementation** (November 2024-December 2024 | If you were advising health managers or health staff in your sites on how to identify and take action on the drivers and causes of zero-dose, which aspects of the ZDLA drivers’ approach would you recommend?<br><br>What are the strengths and weaknesses of the approach you used to identify zero-dose drivers and root causes as compared to the current approach being used by health workers and managers in your sites? |
| **During intervention implementation** (December 2024-November 2025) | What did you learn about drivers, including gender?<br><br>What did you learn about applying LxD drivers principles? |
| **Post-intervention implementation** (November 2025-January 2026) | Reflect on how your understanding of drivers and root causes has evolved since implementing LxD interventions. Provide a high-level summary of changed insights.<br><br>Reflect on the value added by the LxD approach overall, as compared to typical programmatic approaches in immunization. Consider the contribution of each component [including drivers]<br><br>Identify which LxD processes/tools were most useful, less useful, or need adaptation. |

**Supplementary table 3. EGH Vaccine Delivery Framework domain, sub-domain, and component driver themes used for ZDLA.** Component driver themes reflect themes that were included as in-line prompts for initial driver assessments; however, they were not considered exhaustive of potential drivers, and ZDLA teams were encouraged to add themes as applicable. Notes on adaptations reflect changes relative to a version of the original EGH Vaccine Delivery Framework that had been refined for ZDLA; as such, exact domain and sub-domain nomenclature do not precisely match earlier iterations of this framework.[21,22] EGH=Exemplars in Global Health. ZDLA=Zero-Dose Learning Agenda.

| Domain | Sub-domain | Components driver themes | Notes on adaptions implemented during ZDLA |
| --- | --- | --- | --- |
| **Intent** | **Awareness & Knowledge** | - **General knowledge of vaccines** (including what they are, what they do, potential benefits/expectations)<br>- **Knowledge of child vaccine schedule and doses** (including if/when their child is due)<br>- **Knowledge of how to vaccinate** (including logistics like where to go and when services are offered) | |
| | **Perceptions & Attitudes** | - **Perceptions of vaccination importance** (including views of disease risk)<br>- **Perceptions of vaccination effectiveness**<br>- **Perceptions of vaccination safety and side effects (**including a range of potential post-vaccination experiences and outcomes)<br>- **Trust in vaccines and vaccination***<br>- **Trust in the health system and healthcare providers** | ***“Trust in vaccines and vaccination”** was originally reflected under **Norms*** |
| | **Agency** | - **Ability to make decisions to vaccinated**<br>- **Ability to bring their child to be vaccinated** [on their terms and capacity] | |
| | **Norms** | - **Family norms around vaccines and vaccination***<br>- **Cultural, social, and/or religious norms around vaccines and vaccination**<br>- **Cultural, social, and/or religious norms around broader health services and behaviors** (including pregnancy and postnatal practices) | * ***“Family norms”** was originally reflected within **“Individual values and beliefs”*** |
| **Access** | **Accommodation & Acceptability** | - **Acceptability of vaccine services relative to caregiver schedules and priorities** (including convenience and ease relative to family routines)<br>- **Direct caregiver costs of vaccination and vaccination services** (including services, cards, post-vaccination medication)<br>- **Indirect costs of vaccination** (including transportation costs, lost income seeking or managing vaccination, time demands) | |
| | **Structural Barriers** | - **Proximity to vaccination services** (facilities, outreach sites, and/or alternative locations where sessions are offered)<br>- **Travel modalities for vaccination services**<br>- **Travel infrastructure** (including roads and broader environment; *also can reflect on effects of climate-related events like flooding)*<br>- **Safety and/or security of seeking vaccination services** | |
| **Readiness** | **Workforce** | - **HCW availability** (including relative to population size or demand, as well as their roles and workloads)<br>- **Training and supervision (**including overall support relative to their roles and workloads)<br>- **Financial support and resources** (including direct compensation as well as financial support to complete tasks related to vaccination) | *Original prompts expressly considered **Vaccinators** and **Community Health Workers** (or equivalent) separately* |
| | **Supply** | - **Vaccine supply and** stock (including at sessions, local stores, and/or national levels)<br>- **Vaccination supplies and equipment** (including syringes, IPC equipment, paracetamol)<br>- **Cold chain, transportation, and related equipment**<br>- **Facility infrastructure and systems** (including facility or outreach site structures, clean room, electricity) | |

| Domain | Sub-domain | Components driver themes | Notes on adaptions implemented during ZDLA |
| --- | --- | --- | --- |
| **Service Delivery** | **Session Availability & Planning** | - **Session availability** (fixed, outreach, mobile), per planning or guidelines<br>- **Data systems for vaccination inputs** (including vaccine orders and logistics) **and outputs** (including doses administrated and tracking such as immunization registries)<br>- **Existence and implementation quality of microplanning, review processes, and service delivery adaptations** based on feedback mechanisms | ***All components had originally been reflected under Readiness*** |
| | **Service Quality** | - **Consistent implementation of expected activities or tasks related to vaccination** (including mobilization, counseling, point of service procedures, after-care)<br>- **Adherence to content of care guidelines for service related to vaccination** (including mobilization, counseling, point of service, after-care support and/or provision of medication for side-effect management)<br>- **Adherence to safety standards** (including safe injection practices and IPC)<br>- **Adherence to implementation practices** (including vial opening practices, vaccination card or documentation expectations) | ***All components had been reflected in Prior experiences (Intent) and Vaccinator characteristics (namely approaches toward caregivers)***<br><br>*Original prompts expressly considered service experiences with **immunization** (“Prior experiences with vaccines or vaccination” and **general health services** (“Prior experiences at a health facility and/or with a health provider”) separately* |
| | **Service Experience** | - **Patient/client experiences with overall service satisfaction** (including the receipt of expected services)<br>- **Patient/client experiences with HCW/staff interpersonal interactions** (including respect and responsiveness to expressed needs)<br>- **Patient/client experiences with accessibility** (including language concordance, visual aids accompanying text-heavy materials)<br>- **Patient/client experiences with receiving timely care** (including wait time for services) | |

**Supplementary table 4. Detailed ethical considerations for each ZDLA team**. Ethical considerations provided here are drawn from documentation from ZDLA teams.[1,3,4,6,8,9,11,13] ZDLA=Zero-Dose Learning Agenda. DRC=Democratic Republic of the Congo.

| Country | ZDLA team* | Ethical considerations |
| --- | --- | --- |
| DRC | [DRC ZDLA team] | Generic [DRC ZDLA team] protocol was approved by the KSPH Ethics review committee, The work used participatory human-centered design and continuous learning approaches with parents, community leaders, religious leaders, RECOs, private providers, health-zone teams, DPS/EPP, and EPI actors. Ethical safeguards emphasized informed participation, respectful community entry, use of de-identified monitoring and learning data, and engagement through existing health-system and community structures. No additional regulated clinical trial or medical research activity was indicated in the available slides. |
| Ethiopia | [Ethiopia ZDLA team] | For Ethiopia ZDLA work, ethical review for the study was granted by the Ethiopian Public Health Association (EPHA)’s institutional review board (protocol reference number EPHA/00/333/24). Informed consent for all was collected by signature for all participants included in the study results. |
| India | [India ZDLA team 1] | This project, a quality improvement initiative, was undertaken with due approvals from the Government of Uttar Pradesh to improve last-mile immunization services and as this was an implementation support activity, it did not require formal institutional ethical review. Additionally, this manuscript does not contain any data that could identify children or their caregivers. |
| | [India ZDLA team 2] | This was a programmatic exercise; the project team did not seek formal ethical approval from an institutional review board before commencing the work. Approval to conduct the investigation was obtained from the relevant and appropriate government stakeholders, specifically, the Directorate of Family Welfare for Uttar Pradesh and the State Health Society, Bihar. |
| | [India ZDLA team 3] | Ethical approval for the activities was obtained by [India ZDLA team 3] from Institutional Ethics Committee of IIMS&R Integral University, Lucknow prior to commencement of data collection. The activities were implemented in collaboration with government health authorities. Informed consent was obtained from participants before interviews and other participant-level data collection activities. Appropriate measures were taken to maintain confidentiality and protect participant identities. |
| Kenya | [Kenya ZDLA team] | The work was integrated into NVIP's 2024–2025 annual work plans. Maseno University Ethics and Review Committee approved all activities; informed consent was obtained from all participants. SCHMT sub-teams provided oversight and ensured health system integration. |
| Nigeria | [Nigeria ZDLA team] | For initial diagnostic work, ethical approval was received from Kano State Health Research and Ethics Committee (SHREC) with the following protocol number: SHREC/2023/443. Written informed consent was obtained from all participants, and all data were stored in secure servers. Quantitative and qualitative analyses were conducted using de-identified data, removing any potential personal identifiers. For intervention co-design and implementation activities, ethical approval also was received from the Kano SHREC (SHREC/2026/7709). Written informed consent was obtained from all participants. |
| Pakistan | [Pakistan ZDLA team] | This work was conducted as programmatic learning with formal approval from Pakistan’s Expanded Program on Immunization (EPI) and the Polio Eradication Initiative (PEI) under the Sindh Government’s Health Department. All participants in programmatic consultations were informed of the purpose of data collection and provided consent. Anonymity was maintained throughout. Participants were informed that information gathered would be used to improve programmatic understanding of immunization disengagement. As a program implementation and evaluation activity, formal ethics review board approval was not required. |

*ZDLA teams have been de-identified for peer review, and are thus reported as “[Country ZDLA team]”.

**Supplementary figure 1. Gendered drivers of ZD across ZDLA sites by EGH domains.** Highlighted driver themes indicate their presence as a ZD driver in most ZDLA sites. ZD drivers that occurred in more limited settings are indicated by color-coded dots for each country, reflecting the presence of this driver in at least one ZDLA site for that country. ZD=zero-dose. ZDLA=Zero-Dose Learning Agenda. EGH=Exemplars in Global Health. DRC=Democratic Republic of the Congo. FLHW=Frontline health worker.

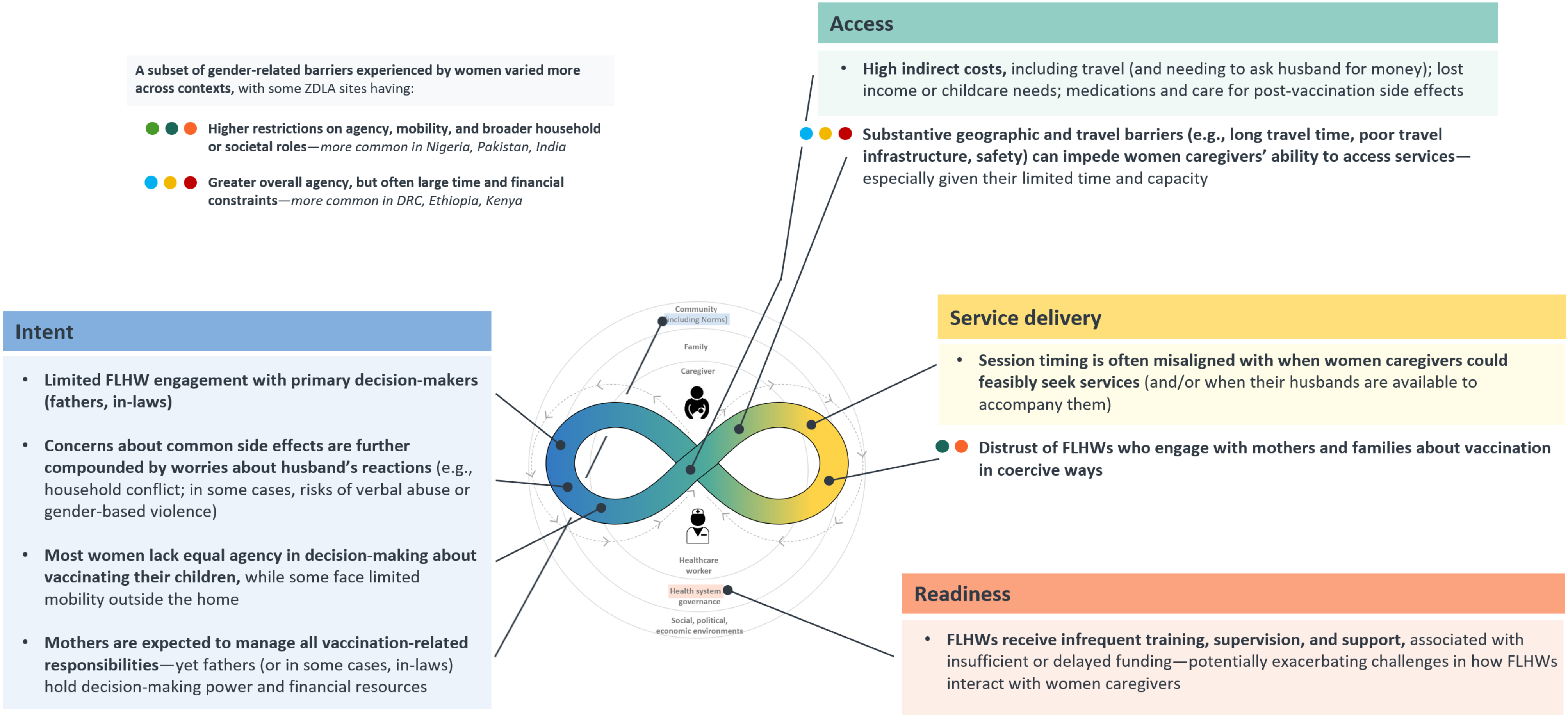

**Supplementary figure 2. Examples of how drivers of ZD varied across and within countries.** ZDLA sites where a particular driver theme was prevalent are represented by dots color-coded by country. In some contexts, driver themes varied more sub-nationally than in others; as such, the presence of a given driver theme should not be interpreted as one that is widely prevalent beyond the sites included in this work. ZD=zero-dose. ZDLA=Zero-Dose Learning Agenda. DRC=Democratic Republic of the Congo. FLHW=Frontline health worker.

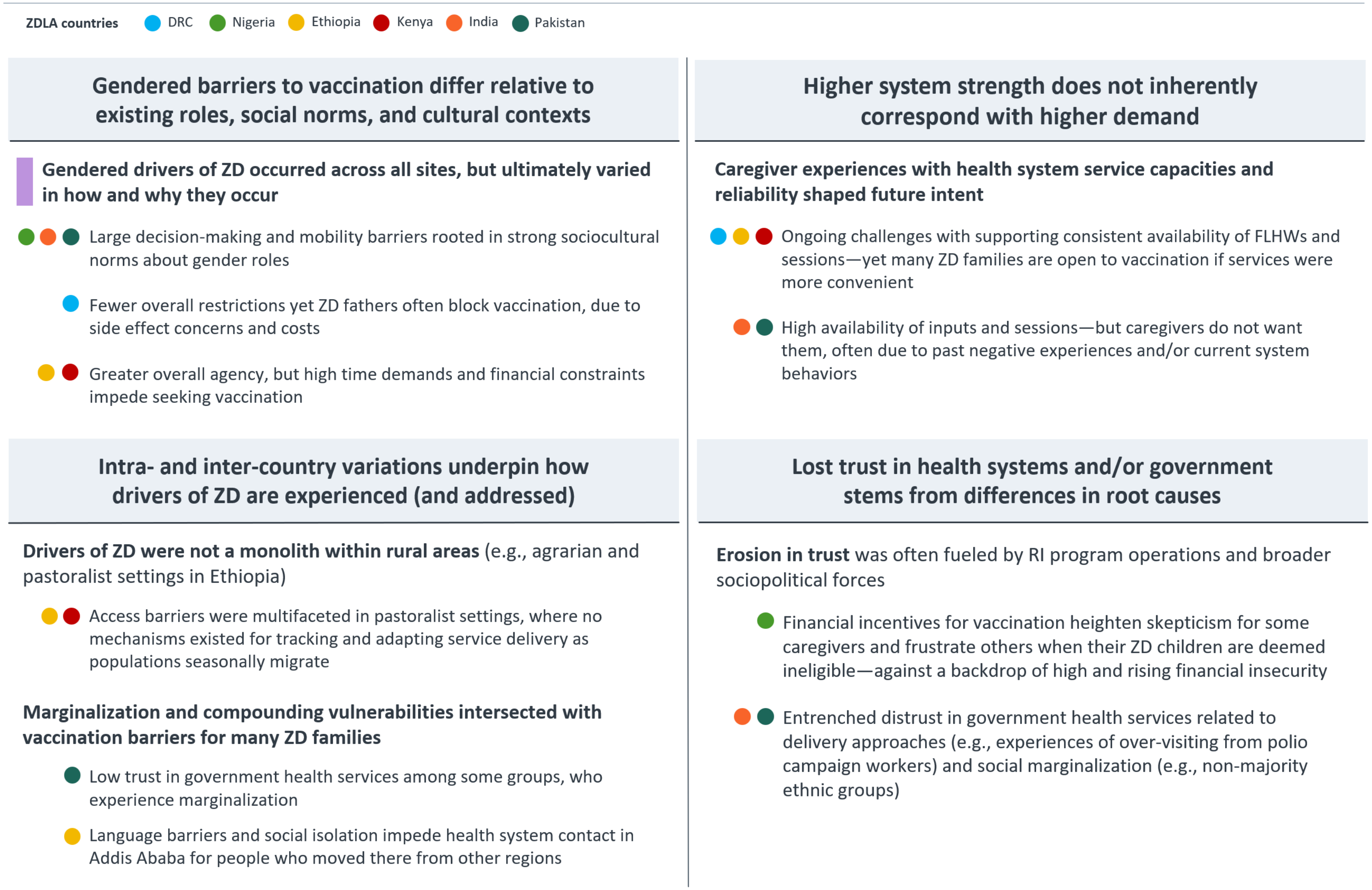

**Supplementary figure 3. Examples of triangulated quantitative and qualitative evidence around indirect costs of vaccination and its role in ZD across ZDLA sites**. Quantitative data reported here reflect different survey questions and response options, as well as survey designs; as such estimates should not be viewed as directly comparable across sites. In the case of India, responses are pooled across multiple sites and implementing teams. Further detail about data sources, survey questions and specific responses, and corresponding estimates can be found in the supplementary materials (pp 2-13; Supplementary table 1). Included quotations are illustrative, not comprehensive, in reflecting the presence or absence of a given experience or vaccination barrier.

**% ZD caregivers with time constraints or competing demands**
as a reported reason why their child was not vaccinated

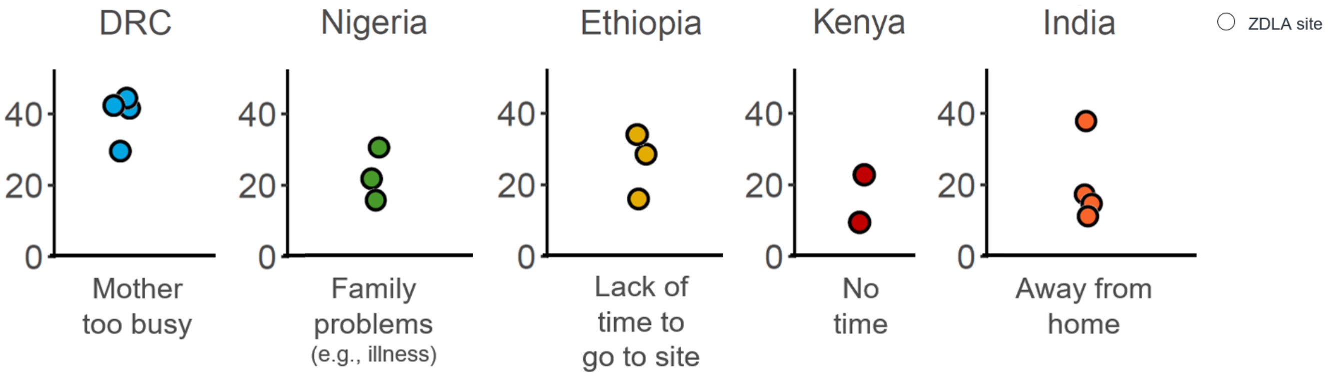


***ZD caregiver perspectives***

"**I don't have enough time,** that why I didn't take her to the hospital and get the injection”
*–ZD mother, rural Kano, Nigeria*

**“I have also other children and am busy with providing a living, we didn’t give attention to vaccination.”**
*–ZD father, Addis Ababa, Ethiopia*

**“I’m very busy usually**. I’m at the shop mostly, how will I go?....It’s just us—we don’t get the time.
**We’re not scared of it [vaccination], we just don’t find the time.”**
*–ZD mother, rural Bihar, India*

**Supplementary figure 4. Examples of triangulated quantitative and qualitative evidence around poor service experience and its role in ZD across ZDLA sites.** Quantitative data reported here reflect different survey questions and response options, as well as survey designs; as such estimates should not be viewed as directly comparable across sites. Further detail about data sources, survey questions and specific responses, and corresponding estimates can be found in the supplementary materials (pp 2-13; Supplementary table 1). Included quotations are illustrative, not comprehensive, in reflecting the presence or absence of a given experience or vaccination barrier.

**% ZD caregivers citing poor service experiences**
as a reported reason why their child was not vaccinated

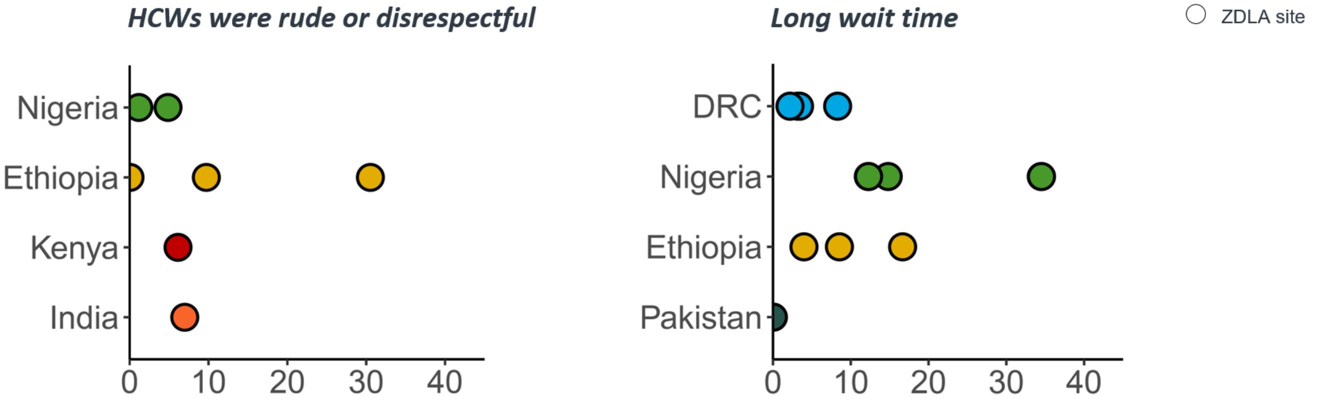



***ZD caregiver perspectives***

"chilla dete hain – toh kyun jaaye?”
**“[they shout at us, why should we go?]"**
*–ZD caregiver, rural Uttar Pradesh, India*

"In the social hospital, it's very crowded, so it takes us a lot of time there. **The staff's behavior is not good, and they are always angry.”**
*–ZD mother, Karachi, Pakistan*

"**I went three times to get my child vaccinated**....but I couldn't find a health worker at the facility to administer the vaccine. **Then I got frustrated and stopped going**”
*–ZD mother, rural Ethiopia*

**“[The health center] does not take care of our children when they are sick**,
while it is you who give them the vaccine..."
*–ZD mother, Tshopo, DRC*

### References


1. Tendo-Bugondo C, Abedi M, Lieke O, et al. From Determinants to Co-Created Solutions: A Human-Centered Design Approach to Address Zero-Dose Children in Pilot Sites in Tshopo Province, DRC. Under review.

2. PATH Living Labs. *Programme d’apprentissage Des Enfants Zéro-Dose (Tshopo): Que Faut-Il Pour Concevoir Des Interventions Visant à Lutter Contre Les Facteurs à La Base Des Zéro Dose*. PATH Living Labs; 2026. https://www.technet-21.org/en/resources/report/programme-d-apprentissage-des-enfants-zero-dose-tshopo-que-faut-il-pour-concevoir-des-interventions-visant-a-lutter-contre-les-facteurs-a-la-base-des-zero-dose

3. Duguma D, Asfaw A, Terefe N, et al. Bridging Vaccination Barriers for Zero-Dose Children in Urban Slums: Experiences from Implementing Human-Centered Design with Continuous Learning, Addis Ababa, Ethiopia. Under review.

4. Duguma D, Ware F, Teshome Y, et al. Addressing Gendered Barriers Affecting Vaccination Uptake among Zero-Dose Children in Haruka Woreda, Afar Region, Ethiopia. Under review.

5. CHAI Ethiopia Vaccines Program. *ZDLA Final Report*. CHAI Ethiopia; 2026. https://www.technet-21.org/en/resources/report/zdla-ethiopia-final-report

6. Obong’o C, Omar S, Wanjiru S, et al. Applying Human-Centered Design and Iterative Programming to Identify and Reach Zero-Dose and Under-Immunized Children in Kenya: Lessons from the Zero-Dose Learning Agenda. Under review.

7. PATH Living Labs. *Applying Human Centered Design and Iterative Programming to Identify and Reach Zero Dose and Under Immunized Children in Kenya*. PATH Living Labs; 2026. https://www.technet-21.org/en/resources/report/applying-human-centered-design-and-iterative-programming-to-identify-and-reach-zero-dose-and-under-immunized-children-in-kenya

8. Kumar P, Agrawal A, Fatma A, et al. Closing gaps in reaching zero-dose children in urban India: Experiences and lessons learned from applying learning-by-doing practices in Uttar Pradesh and Bihar. Under review.

9. Gupta A, Kumar D, John A, et al. Strengthening last mile immunization service delivery to address Zero Dose and under-vaccination in Uttar Pradesh, India: A Program Science approach. Under review.

10. Gupta A, Vinayak SP, Shukl MK, et al. Learning by Doing: From Identifying Zero-Dose Drivers to Co-Designing and Iteratively Refining Solutions Using Human-Centred Design in Uttar Pradesh and Bihar, India. Under review.

11. Ahmed M, Ezumah F, Adeyoyin A, et al. Learning by Doing in Practice: Human-Centered, Iterative Programming to Reach Zero-Dose Children in Kano State. Under review.

12. CHAI Nigeria. *Kano Zero-Dose Learning Agenda: Zero Dose Interventions, Costing, & Lessons Learned*. CHAI Nigeria; 2026. https://www.technet-21.org/en/resources/report/kano-zero-dose-learning-agenda-zero-dose-interventions-costing-lessons-learned

13. Khan HQ, Amir M, Kumar R, et al. From Diagnosis to Adaptive Implementation: A Learn-by-Doing Pathway for Reaching Zero-Dose Children in Karachi. Under review.

14. Impetus Advisory Group. *Zero Dose Learning Agenda: Overall Findings Report | Pakistan*. Impetus Advisory Group; 2026. https://www.technet-21.org/en/resources/report/zero-dose-learning-agenda-overall-findings-report-pakistan

15. Kinshasa School of Public Health (KSPH). *Enquête de Couverture Vaccinale (ECV) 2021*. KSPH; 2021.

16. Kinshasa School of Public Health (KSPH). *Enquête de Couverture Vaccinale (ECV) 2022*. KSPH; 2022.

17. Kinshasa School of Public Health (KSPH). *Enquête de Couverture Vaccinale (ECV) 2023*. KSPH; 2023.

27. *National Immunization Program Evaluation Research in Ethiopia*. Consortium of CBMP Universities in Ethiopia; 2024.

28. Uttar Pradesh Technical Support Unit (UPTSU). *Zero-Dose Learning Agenda: What It Takes to Design Interventions to Address Local Drivers of Zero-Dose Children*. UPTSU, IHAT, University of Manitoba; 2025.

29. Uttar Pradesh Technical Support Unit (UPTSU). *Overall ZDLA Findings Report*. UPTSU, IHAT, University of Manitoba; 2026.

30. Uttar Pradesh Technical Support Unit (UPTSU). *ZDLA Drivers*. UPTSU, IHAT, University of Manitoba; 2025.

31. Varma R, Dehury B, Thacker D, Singh S, Anthony J, Prakash R. *Findings From a Rapid Assessment Survey in 100 Aspirational Blocks to Improve RI Coverage In Uttar Pradesh: Evidence Brief 1*. India Health Action Trust (IHAT); 2023. https://www.ihat.in/resources/ri-evidence-brief-1-ras/

32. Prakash R, Kumar P, Dehury B, et al. Preventing vaccine drop-outs: Geographic and system-level barriers to full immunization coverage among children in Uttar Pradesh, India. *Vaccine X*. 2025;23:100613. doi:10.1016/j.jvacx.2025.100613

33. International Institute for Population Sciences (IIPS), ICF. *National Family Health Survey (NFHS-5), 2019-21: India: Volume I*. IIPS; 2021. https://dhsprogram.com/pubs/pdf/FR375/FR375.pdf

34. JSI India. *Zero Dose Learning Agenda (ZDLA)*. JSI India; 2025.

35. JSI India. *Zero Dose Learning Agenda: Overall Report*. JSI India; 2026.

36. William J Clinton Foundation (WJCF). *Zero Dose Learning Agenda: Our Work through Drivers*. WJCF; 2025.

37. William J Clinton Foundation (WJCF). *ZDLA: Overall Findings Report*. WJCF; 2026.
